# Natural history and prognostic factors in adults with telomere biology disorders

**DOI:** 10.64898/2026.12.06.26369786

**Authors:** Alejandro Ferrer, Eva M. Carmona, Madeline A. Franke, Allison M. LeMahieu, Markie Zimmer, David Sanborn, Bradley Johnson, Yael Kusne, Surbhi Shah, Ana C. Zamora, Kathyrn T. del Valle, Laura Ongie, Kristen B. McCullough, Tariq Kewan, Ajoy L. Dias, Jodi L. Rindflesch, Douglas A. Simonetto, Patrick S. Kamath, Avni Y. Joshi, Cassie C. Kennedy, Terra L. Lasho, Christy M. Finke, Amar Zaidan, Christopher M. Sande, Daria V. Babushok, Mrinal M. Patnaik, Abhishek A. Mangaonkar

## Abstract

Telomere biology disorders (TBDs) are inherited disorders of impaired telomere maintenance associated with accelerated cellular aging and heterogeneous, multisystem involvement. Contrary to pediatric counterparts, the natural history of adult-diagnosed TBD, mortality relative to the general population, and factors associated with survival remain incompletely characterized. In this observational cohort study with a prospectively evaluated subgroup, we benchmark transplant-censored and transplant-free overall survival, standardized mortality ratio (SMR), and associated prognostic factors with external validation. The discovery cohort included 113 adults with TBD [median age at diagnosis, 56 (IQR, 42-64) years; 67 (59%) male]. Interstitial lung disease (ILD) was present in 64 (63%), bone marrow failure/associated hematological abnormalities in 53 (47%), and hepatic fibrosis or cirrhosis in 21 (30%) evaluable patients. During a median follow-up of 2 years, there were 27 (24%) deaths, most commonly due to progressive ILD (59%). Mortality in adults with TBD was higher than expected compared with an age, sex, and calendar-year matched general population [SMR, 16.25 (95% CI: 10.19-24.61)]. In transplant-censored analyses, ILD was associated with worse overall survival [hazard ratio, 5.54; (95% CI: 1.63-18.9)]. The association between ILD and adverse survival was confirmed in the external validation cohort of 53 patients [HR 3.1, (95% CI: 1.01-9.21)], and in a stringently-defined TBD subgroup (HR 4.4, 95% CI: 1-21; *P*=0.03). In summary, mortality in adult TBD patients was substantially higher than expected relative to the general population, with ILD as an adverse prognostic factor. These findings support risk stratification and longitudinal surveillance in adult TBD patients with pulmonary involvement.

**Artifical intelligence use:** The authors acknowledge the use of ChatGPT within the Mayo Clinic–approved workspace for minor formatting assistance and improvements in sentence clarity. AI was not used to generate data. The authors take full responsibility for the final content of the manuscript.

## INTRODUCTION

Telomere biology disorders (TBDs) are inherited disorders of impaired telomere maintenance characterized by premature aging, cellular senescence and progressive, multisystem disease.^1–6^ Recognition of TBDs is essential given their multisystem manifestations, including haematological, immunological, pulmonary, and hepatic involvement. Diagnosis may be challenging and often depends on careful assessment of personal and family history, particularly in adults with attenuated clinical phenotypes. In children, TBDs frequently present with bone marrow failure and may manifest as dyskeratosis congenita, classically characterized by oral leukoplakia, nail dystrophy, and reticulate skin pigmentation.^3^ In contrast, adults often present with heterogeneous multiple organ involvement, often with absent classic mucocutaneous features.^2, 7, 8^

TBDs diagnosed in adulthood are commonly associated with germline variants in *TERT*, *TERC*, and *RTEL1* and may manifest as interstitial lung disease (ILD), bone marrow failure, hepatic fibrosis/cirrhosis or portosinusoidal vascular disease, immunodeficiency, bone disease, vascular abnormalities, mucocutaneous features, premature graying of hair, and hematologic or nonhematologic malignancies. Despite multiple descriptive cohorts of adult patients with TBD, data defining their natural history, relative mortality compared to the general population, and prognostic associations remain limited.

In this observational cohort study, we report a clinically and genetically annotated cohort of adults with TBDs (including a prospectively evaluated subgroup) and assess transplant-censored and transplant-free overall survival, quantify excess mortality, and identify clinical factors associated with survival.

## METHODS

This was an observational cohort study with a prospectively evaluated subgroup. After institutional review board approval, 113 adult patients with TBD (diagnosed at age 18 years or older) at two tertiary referral institutions (Mayo Clinic in Minnesota, and Mayo Clinic in Arizona) were included as the discovery cohort. In the discovery cohort, 89 underwent prospective evaluation through an interdisciplinary TBD clinic as part of an ongoing natural history study (NCT02958462). The remaining 24 patients were evaluated outside the study by physicians at Mayo Clinic and met the same prespecified diagnostic criteria for TBD. Telomere length (TL) was assessed through clinical flow cytometry fluorescence in-situ hybridization (FlowFISH) as previously described.^9, 10^ Clinical and laboratory data were retrospectively abstracted, including pulmonary imaging findings, lung volumes and pulmonary function test results, noninvasive assessments of hepatic fibrosis using magnetic resonance elastography or vibration-controlled transient elastography, and bone density assessments. All pulmonary imaging reports were centrally reviewed by a pulmonologist. For analysis, radiographic patterns were grouped as UIP/probable UIP or other fibrotic patterns. Germline and somatic genetic testing were performed on peripheral blood through comprehensive targeted panels for known TBD genes and myeloid neoplasia-associated genes, respectively **(supplementary table 1-3)**.

TBD was diagnosed in patients who met the following criteria: (1) at least one clinical feature suggestive of TBD—bone marrow failure/associated hematological abnormalities, interstitial lung disease, hepatic cirrhosis/fibrosis, premature hair graying, or a significant family history— together with either lymphocyte telomere length (LTL) below the 10th percentile or a pathogenic/likely pathogenic variant in a known TBD-associated gene; and (2) for patients with a variant of uncertain significance (VUS) in a known TBD-associated gene or no detected TBD-associated variant, either LTL below the 1st percentile or at least two of the aforementioned clinical features, in addition to meeting criterion 1. Definitions for the clinical features are included in **supplementary table 4**.^11, 12^ Diagnosis was centrally confirmed independently by two experts for accuracy.

Patient characteristics were summarized as medians with interquartile ranges (IQRs) for continuous variables and frequencies with percentages for categorical variables. Between-group comparisons were performed using the Kruskal–Wallis test for continuous variables and the chi-square test for categorical variables. Overall survival (OS) was estimated using the Kaplan-Meier method from the date of TBD diagnosis, defined as the date of the first diagnostic telomere length or germline genetic test, whichever occurred earlier, to death or last follow-up. Causes of death were adjudicated through a central review of clinical records; deaths for which a cause could not be reliably established were classified as having an unknown cause.

Cox proportional hazards regression was used to evaluate factors associated with mortality. To account for the potential influence of organ transplantation on survival estimates in TBD [as per previous report ^13^] and to better characterize the natural history of adult TBD, we performed both transplant-censored analysis (TCOS), in which patients were censored at the time of first organ transplantation, with only death considered as an event and transplant-free survival (TFS), in which either death or first organ transplantation were considered as events. Multivariable Cox models were used for adjusted analyses, and Benjamini-Hochberg (BH) correction was employed for multiple comparisons. Due to missing data on several covariates, multiple imputation was performed as a sensitivity analysis. Furthermore, competing-risk regression was performed to evaluate mortality with organ transplantation treated as a competing event, with associations reported as subdistribution hazard ratios (sHRs) and 95% confidence intervals. In order to confirm these findings, an independent validation cohort of 53 adult patients that met the same predetermined diagnostic criteria for TBD from the University of Pennsylvania was included. Expected mortality was estimated using sex-, age-, and calendar year–specific mortality rates from the Human Mortality Database United States period life tables. Expected survival was calculated using the Ederer and Heise method,^14^ and the standardized mortality ratio (SMR) was calculated as the ratio of observed to expected deaths.

As an exploratory analysis in the discovery cohort, ILD was also objectively assessed using a Computer-Aided Lung Informatics for Pathology Evaluation and Rating (CALIPER) system tool, a quantitative CT analysis software as per previously published methods.^15^ Among patients with serial CT examinations, associations between quantitative CALIPER-derived measures and ILD progression categories were performed using linear mixed-effects models with each patient as a random effect. Analyses were conducted using R (version 4.6.2).

## RESULTS

In the discovery cohort, 113 patients met criteria for TBD with median age at diagnosis of 56 [interquartile range (IQR): 42-64] years and age at first referral of 54 (IQR: 40-64) years with 67 (59%) males. The cohort was predominantly White (102 [90%]); 4 patients (4%) were Asian, 1 (1%) was Black, and race was other, unknown, or not disclosed in 6 (5%) patients. Regarding ethnicity, 7 patients (6%) were Hispanic or Latino, 103 (91%) were not Hispanic or Latino, and ethnicity was unknown or not disclosed in 3 (3%). Fifty-one (46%) patients had LTL <1^st^ percentile and 60 (54%) patients had LTL between the 1^st^ and the 10^th^ percentile. Germline testing was available in 113 patients with a TBD-specific variant noted in 96 (85%) patients. The classification of these variants as per standard ACMG criteria included 33 (29%) pathogenic, 4 (4%) likely pathogenic, and 59 (52%) variants of uncertain significance (VUS). Germline variants most frequently affected the following genes: 53 (47%) *TERT*, 25 (22%) *RTEL1*, 11 (10%) *TERC*, and 4 (4%) *NAF1* consistent with previous reports.^1–3, 16, 17^ No TBD-associated germline variant was identified in 17. All 17 of these patients had LTL below the 10th percentile and met the prespecified diagnostic criteria: 14 had LTL below the 1st percentile and at least 1 qualifying clinical feature, whereas the remaining 3 had at least 2 qualifying clinical features.

Primary clinical manifestations included ILD (n=64, 63%), bone marrow failure/associated hematological abnormalities (n=53, 47%), hepatic fibrosis or cirrhosis (n=21, 30%), osteoporosis (n=20, 23%), and osteopenia (n=20, 24%). Among patients with ILD, 34 (57%) had a UIP/probable UIP pattern. Portal hypertension was present in 17 patients (23%) and portosinusoidal vascular disease (PSVD) in 7 (9%). Hematologic malignancies included myelodysplastic syndromes (MDS) in 13 patients (12%) and acute myeloid leukemia (AML) in 4 (4%, 3 with prior MDS), and 1 with multiple myeloma. The median age at diagnosis was 55 years for ILD (range: 19–73), 52 years for hepatic disease (range: 19–77), and 52 years for bone marrow failure/associated hematological abnormalities (range: 20–75), consistent with diagnosis in adulthood. Solid tumor malignancies were observed in 38 patients (34%), consistent with the increased cancer susceptibility previously reported in TBDs^18–20^; the cancer spectrum in this cohort has been described in detail elsewhere.^21^ Somatic variants in hematopoietic cells were detected in 58 patients (51% of the overall cohort), including 47 of 85 evaluable (55%) patients with pathogenic/likely pathogenic (P/LP) variants, most frequently in DNA damage response and repair genes (*PPM1D* or *TP53*; n=23) **(table 1).**

**Table 1.** Patient and clinical characteristics of adults with telomere biology disorders in the discovery cohort.

|  | **Overall (n=113)** |
|---|---|
| Age at TBD diagnosis, median (IQR) | 56.0 (42.0, 64.0) |
| Age at referral, median (IQR), Evaluable=100 | 54.0 (40.0, 64.0) |
| Gender, n (%) |  |
| Female | 46 (41) |
| Male | 67 (59) |
| Labs at first referral, median (IQR), Evaluable=103 |  |
| Hemoglobin (g/dL) | 13.5 (11.2, 14.3) |
| RBC (x10<sup>12</sup>/L) | 4.0 (3.3, 4.6) |
| Platelets (x10<sup>9</sup>/L) | 168.0 (84.0, 230.0) |
| WBC (x10<sup>9</sup>/L) | 5.4 (3.5, 7.4) |
| MCV (fL) | 98.3 (93.0, 104.7) |
| RDW (%) | 13.8 (12.9, 14.9) |
| HbF (%), Evaluable=34 | 0 (0, 4.4) |
| Neutrophils (x10<sup>9</sup>/L) | 3.1 (1.8, 4.7) |
| Lymphocytes (x10<sup>9</sup>/L) | 1.4 (1.0, 1.9) |
| Monocytes (x10<sup>9</sup>/L) | 0.5 (0.3, 0.6) |
| Absolute reticulocyte count (x10<sup>9</sup>/L), Evaluable=48 | 63.6 (44.7, 71.6) |
| Organ-specific allogeneic transplant, n (%) | 24 (21) |
| Hematopoietic/BMT | 6 (5) |
| Liver | 2 (2) |
| Lung | 17 (15) |
| Osteoporosis, n (%), Evaluable =86 | 20 (23) |
| Osteopenia, n (%), Evaluable =85 | 20 (24) |
| Bone marrow failure/associated hematological abnormalities, n (%) | 53 (47) |
| Any BM dysplasia, n (%), Evaluable =73 | 23 (32) |
| MDS or AML, n (%) | 14 (12) |
| Pulmonary function tests, median (IQR) |  |
| FEV1 absolute (L), Evaluable =97 | 2.6 (2.1, 3.2) |
| FEV1 percent predicted (%), Evaluable =101 | 86.0 (73.0, 100.0) |
| FVC absolute (L), Evaluable =103 | 3.2 (2.5, 3.9) |
| FVC percent predicted (%), Evaluable=100 | 84.8 (68.0, 101.7) |
| FEV1/FVC, Evaluable =93 | 82.4 (76.4, 87.9) |
| DLCO corrected, Evaluable=62 | 18.3 (11.4, 25.4) |
| DLCO% corrected, Evaluable =84 | 68.0 (48.0, 83.5) |
| CD4 absolute, median (IQR), Evaluable =69 | 639.0 (398.0, 864.0) |
| CD8 absolute, median (IQR), Evaluable =70 | 356.5 (236.0, 604.0) |
| 4/8 ratio, median (IQR), Evaluable =70 | 1.7 (1.1, 2.5) |
| Absolute NK, median (IQR), Evaluable =70 | 195.0 (116.0, 254.0) |
| Pulmonary fibrosis, n (%), Evaluable =102 | 64 (63) |
| Radiographic ILD pattern, n (%), Evaluable=60 |  |
| UIP/probable UIP | 34 (57) |
| Other fibrotic patterns | 26 (43) |
| Hepatic fibrosis, n (%), Evaluable=71 | 21 (30) |
| Portosinusoidal vascular disease n(%), Evaluable=82 | 7 (9) |
| Hepatic fibrosis stage, n (%), Evaluable=19 |  |
| Stage 1-2 | 5 (26) |
| Stage 2-3 | 4 (21) |
| Stage 3-4 | 4 (21) |
| Stage 4 or cirrhosis | 6 (32) |
| Lymphocyte telomere percentile, n (%), Evaluable=111 |  |
| <1 | 51 (46) |
| 1-10th | 60 (54) |
| Granulocyte telomere percentile, n (%), Evaluable=107 |  |
| <1 | 63 (59) |
| 1-10th | 41 (38) |
| >10 | 3 (3) |
| Abnormal cytogenetics, n (%), N=50 | 11 (22) |
| Germline gene variant, n (%), Evaluable=113 |  |
| *NAF1* | 4 (4) |
| *NHP2* | 2 (2) |
| *PARN* | 4 (4) |
| *RTEL1* | 25 (22) |
| *TERC* | 11 (10) |
| *TERT* | 53 (47) |
| *TINF2* | 2 (2) |
| Dual variants (not a mutually exclusive category) | 8 (7) |
| *CTC1* | 1 (1) |
| *WRAP53* | 1 (1) |
| *TERF2* | 1 (1) |
| None | 17 (15) |
| CH pathogenic/likely pathogenic variant, n (%), Evaluable=85 | 47 (55) |
| *TP53* or *PPM1D*, n (%) | 23 (27) |

At a median follow-up of 2 years, 27 patients (24%) had died, most commonly from progressive ILD [16 deaths (59%)]. Other documented causes included progressive malignancy (n=4), transplant-related complications (n=2), end-stage liver disease (n=2), cardiogenic shock (n=1), and small-bowel obstruction (n=1); the cause of death could not be reliably ascertained in 1 patient. After censoring patients at the time of any organ transplantation, the Kaplan-Meier estimate of median transplant-censored overall survival was not reached. Compared with age, sex, and calendar-year matched population, mortality in adult patients with TBD (censored at transplant) was markedly increased (SMR 16.25, 95% CI 10.19-24.61). When transplant and death were considered as events in computing transplant-free survival, the median transplant-free survival was 6 (95% CI 3-7) years. In unadjusted Cox proportional hazards regression model, older age at diagnosis (HR 1.05, 95% CI 1.02-1.08, BH-adjusted *P*=0.011), ILD (HR 5.54, 95% CI 1.63-18.89, BH-adjusted *P*=0.026), osteopenia (HR 5.38, 95% CI 1.90-15.25, BH-adjusted *P*=0.011), and AML (HR 8.02, 95% CI 2.32-27.69, BH-adjusted *P*=0.011) were associated with mortality. Hepatic fibrosis/cirrhosis was nominally associated with increased mortality (HR 3.09, 95% CI 1.01-9.46, *P*=0.048) but did not remain significant after BH correction. When hepatic fibrosis/cirrhosis/PSVD was included together under one category of hepatic dysfunction, there was a non-significant trend of an association with mortality [HR 2.93, 95% CI 0.9-9.25, *P*=0.07]. The presence of a somatic P/LP variant was associated with inferior TCOS (HR, 3.48; 95% CI, 1.32–9.14; *P*=0.01; BH–adjusted *P*=0.045). Among patients with somatic P/LP variants, variants in either *TP53* or *PPM1D* trended towards inferior TCOS, although this association did not reach statistical significance (HR, 2.24; 95% CI, 0.95–5.28; *P*=0.06; BH-adjusted *P*=0.14).

In multivariable analyses, no covariate retained statistical significance after BH correction **(Table 2)**. In multiple imputation sensitivity analyses **(Table 3)**, presence of ILD remained associated with increased mortality after multivariable adjustment (HR 5.98, 95% CI: 1.67-21.47, nominal *P*=0.006), although this association did not retain significance after BH correction (*P*=0.23). None of the evaluated variables were significantly associated with cancer risk **(Supplementary Table 5)**. In a competing-risk analysis treating organ transplantation as a competing event, pulmonary fibrosis remained associated with increased mortality [subdistribution hazard ratio (sHR), 12.35; 95% CI, 1.58-96.76; *P*=0.017], while older age at TBD diagnosis was also associated with increased mortality (sHR per year, 1.07; 95% CI, 1.03-1.11; *P*<0.001, **Supplementary Table 6**). Treatment strategies included lung transplantation (n=17), allogeneic hematopoietic stem cell transplantation (BMT; n=6), and liver transplantation (n=2); 14 patients received danazol and 10 received antifibrotic drugs (nintedanib/nerandomilast/pirfenidone). Given heterogeneous treatment selection and limited numbers, treatment associations with survival or disease progression were not evaluated. Given the number of candidate prognostic variables relative to observed events, we constructed a parsimonious, clinically informed Cox proportional hazards model incorporating age at diagnosis, ILD, and the presence of *TP53* or *PPM1D* pathogenic/likely pathogenic variants. With age modeled as a continuous variable, ILD was associated with an approximately 3-fold higher mortality hazard, although the confidence interval crossed null (HR, 3.1; 95% CI, 0.8-12; *P*=0.07). With age at the cohort median of 56 years, ILD was associated with adverse TCOS (HR, 3.6; 95% CI, 1-13; *P*=0.03) and was the only variable in the model reaching statistical significance **(supplementary table 7).** The findings were directionally consistent in a sensitivity analysis in a more stringently-defined TBD subgroup defined as patients with either LTL below the 1st percentile or a germline pathogenic/likely pathogenic variant (n=72). In this more stringently defined TBD subgroup, ILD remained associated with an approximately 4-fold higher mortality hazard in the multivariable model adjusting for age and the presence of *TP53* or *PPM1D* somatic pathogenic/likely pathogenic variants (HR, 4.4; 95% CI, 1-21; *P*=0.03, **supplementary table 8**).

**Table 2:** Assessing potential prognostic factors and mortality via Cox proportional hazards regression.

|  | Unadjusted |  |  |  | Adjusted |  |  |  |
|  | HR | 95% CI | *P*-value | BH *P*-value | HR | 95% CI | *P*-value | BH *P*-value |
|---|---|---|---|---|---|---|---|---|
| Age at TBD diagnosis | 1.05 | (1.02, 1.08) | 0.001 | 0.011 | 1.06 | (0.97, 1.15) | 0.25 | 0.59 |
| Age at first referral | 1.05 | (1.02, 1.08) | 0.002 | 0.011 | 1.04 | (0.95, 1.14) | 0.36 | 0.69 |
| Female gender | 0.62 | (0.26, 1.45) | 0.27 | 0.40 | 0.95 | (0.17, 5.23) | 0.96 | 0.98 |
| Labs at first referral |  |  |  |  |  |  |  |  |
| Hemoglobin | 0.90 | (0.78, 1.04) | 0.16 | 0.28 | 0.79 | (0.53, 1.17) | 0.24 | 0.59 |
| RBC | 0.74 | (0.49, 1.11) | 0.15 | 0.28 | 0.54 | (0.24, 1.25) | 0.15 | 0.58 |
| Platelets | 1.00 | (0.99, 1.00) | 0.07 | 0.14 | 1.00 | (0.98, 1.01) | 0.30 | 0.67 |
| WBC | 1.09 | (0.95, 1.26) | 0.22 | 0.36 | 1.09 | (0.88, 1.36) | 0.42 | 0.75 |
| MCV | 1.03 | (0.99, 1.08) | 0.13 | 0.26 | 1.11 | (0.99, 1.23) | 0.07 | 0.44 |
| RDW | 1.19 | (1.07, 1.33) | 0.002 | 0.011 | 0.81 | (0.40, 1.66) | 0.57 | 0.77 |
| HbF | 0.91 | (0.60, 1.37) | 0.64 | 0.77 | - | - | - | - |
| Neutrophils | 1.18 | (1.00, 1.41) | 0.05 | 0.13 | 1.20 | (0.91, 1.59) | 0.20 | 0.58 |
| Lymphocytes | 1.12 | (0.99, 1.27) | 0.06 | 0.14 | 0.56 | (0.17, 1.82) | 0.34 | 0.67 |
| Monocytes | 2.41 | (1.39, 4.17) | 0.002 | 0.011 | - | - | - | - |
| Absolute reticulocyte count | 1.00 | (0.98, 1.02) | 0.93 | 0.96 | - | - | - | - |
| Any transplant | 2.01 | (0.74, 5.46) | 0.17 | 0.29 | 5.18 | (0.54, 49.39) | 0.15 | 0.58 |
| Bone marrow | 4.17 | (1.21, 14.38) | 0.024 | 0.08 | 7.41 | (0.33, 164.52) | 0.21 | 0.58 |
| Liver | 6.35 | (0.82, 48.93) | 0.08 | 0.16 | - | - | - | - |
| Lung | 0.90 | (0.21, 3.87) | 0.89 | 0.94 | 5.18 | (0.54, 49.39) | 0.15 | 0.58 |
| Osteoporosis | 1.67 | (0.58, 4.82) | 0.34 | 0.48 | 0.59 | (0.04, 8.91) | 0.71 | 0.87 |
| Osteopenia | 5.38 | (1.90, 15.25) | 0.002 | 0.011 | - | - | - | - |
| Bone marrow failure/associated hematological abnormalities | 0.99 | (0.44, 2.21) | 0.98 | 0.98 | 0.64 | (0.15, 2.78) | 0.56 | 0.78 |
| Bone marrow dysplasia | 1.02 | (0.39, 2.65) | 0.98 | 0.98 | 1.99 | (0.14, 29.43) | 0.62 | 0.77 |
| MDS | 1.28 | (0.38, 4.34) | 0.69 | 0.78 | 1.90 | (0.19, 18.90) | 0.59 | 0.77 |
| AML | 8.02 | (2.32, 27.69) | 0.001 | 0.011 | 7.41 | (0.33, 164.52) | 0.21 | 0.58 |
| Pulmonary function tests |  |  |  |  |  |  |  |  |
| FEV1 absolute | 0.37 | (0.21, 0.67) | 0.001 | 0.011 | 0.18 | (0.04, 0.95) | 0.044 | 0.41 |
| FEV1 percent predicted | 0.97 | (0.95, 0.99) | 0.001 | 0.011 | 0.93 | (0.88, 0.98) | 0.012 | 0.22 |
| FVC absolute | 0.49 | (0.32, 0.77) | 0.002 | 0.011 | 0.21 | (0.04, 0.89) | 0.034 | 0.41 |
| FVC percent predicted | 0.97 | (0.95, 0.98) | <0.001 | 0.011 | 0.92 | (0.87, 0.98) | 0.011 | 0.22 |
| FEV1/FVC | 1.03 | (0.99, 1.08) | 0.18 | 0.29 | 1.21 | (0.99, 1.47) | 0.06 | 0.44 |
| DLCO corrected | 0.92 | (0.85, 0.99) | 0.020 | 0.07 | 0.82 | (0.16, 4.02) | 0.80 | 0.89 |
| DLCO percent predicted corrected | 0.97 | (0.95, 0.99) | 0.004 | 0.018 | 1.14 | (0.76, 1.73) | 0.53 | 0.77 |
| CD4 absolute | 1.00 | (1.00, 1.00) | 0.39 | 0.52 | 1.00 | (1.00, 1.00) | 0.56 | 0.77 |
| CD8 absolute | 1.00 | (1.00, 1.00) | 0.37 | 0.51 | 1.00 | (1.00, 1.00) | 0.56 | 0.77 |
| 4/8 ratio | 1.72 | (1.03, 2.87) | 0.038 | 0.11 | 1.35 | (0.73, 2.50) | 0.34 | 0.67 |
| Absolute NK | 1.00 | (1.00, 1.01) | 0.27 | 0.40 | 1.00 | (1.00, 1.01) | 0.85 | 0.89 |
| ILD | 5.54 | (1.63, 18.89) | 0.006 | 0.026 | - | - | - | - |
| Hepatic fibrosis/cirrhosis | 3.09 | (1.01, 9.46) | 0.048 | 0.13 | 1.64 | (0.37, 7.30) | 0.52 | 0.77 |
| Lymphocyte telomere percentile |  |  |  |  |  |  |  |  |
| <1 | 0.41 | (0.18, 0.97) | 0.043 | 0.12 | 0.14 | (0.02, 1.30) | 0.08 | 0.45 |
| >10 | - | - | - | - | - | - | - | - |
| Granulocyte telomere percentile |  |  |  |  |  |  |  |  |
| <1 | 0.82 | (0.33, 1.99) | 0.63 | 0.77 | - | - | - | - |
| >10 | 1.35 | (0.17, 11.10) | 0.78 | 0.85 | - | - | - | - |
| Abnormal cytogenetics | 1.80 | (0.61, 5.36) | 0.29 | 0.42 | 1.29 | (0.15, 10.89) | 0.81 | 0.89 |
| Germline gene variant |  |  |  |  |  |  |  |  |
| *NAF1* | - | - | - | - | - | - | - | - |
| *NHP2* | - | - | - | - | - | - | - | - |
| *PARN* | 1.36 | (0.16, 11.86) | 0.78 | 0.85 | - | - | - | - |
| *PARN/RTEL1* | - | - | - | - | - | - | - | - |
| *RTEL1* | 1.30 | (0.39, 4.36) | 0.67 | 0.78 | - | - | - | - |
| *TERC* | 1.34 | (0.39, 4.63) | 0.64 | 0.77 | - | - | - | - |
| *TERT* | 0.43 | (0.14, 1.36) | 0.15 | 0.28 | - | - | - | - |
| *TINF2* | - | - | - | - | - | - | - | - |
| Somatic pathogenic/likely pathogenic variant | 3.48 | (1.32, 9.14) | 0.011 | 0.045 | - | - | - | - |
| *TP53* or *PPM1D* | 2.24 | (0.95, 5.28) | 0.06 | 0.14 | 3.35 | (0.50, 22.57) | 0.21 | 0.58 |

Adjusted for bone marrow failure/associated hematological abnormalities, 4/8 ratio, ILD and hepatic fibrosis/cirrhosis
BH = Benjamini-Hochberg correction
Reference groups: Germline variant – none, Lymphocyte telomere percentile (1-10<sup>th</sup>), Granulocyte telomere percentile (1-10<sup>th</sup>).

**Table 3:**
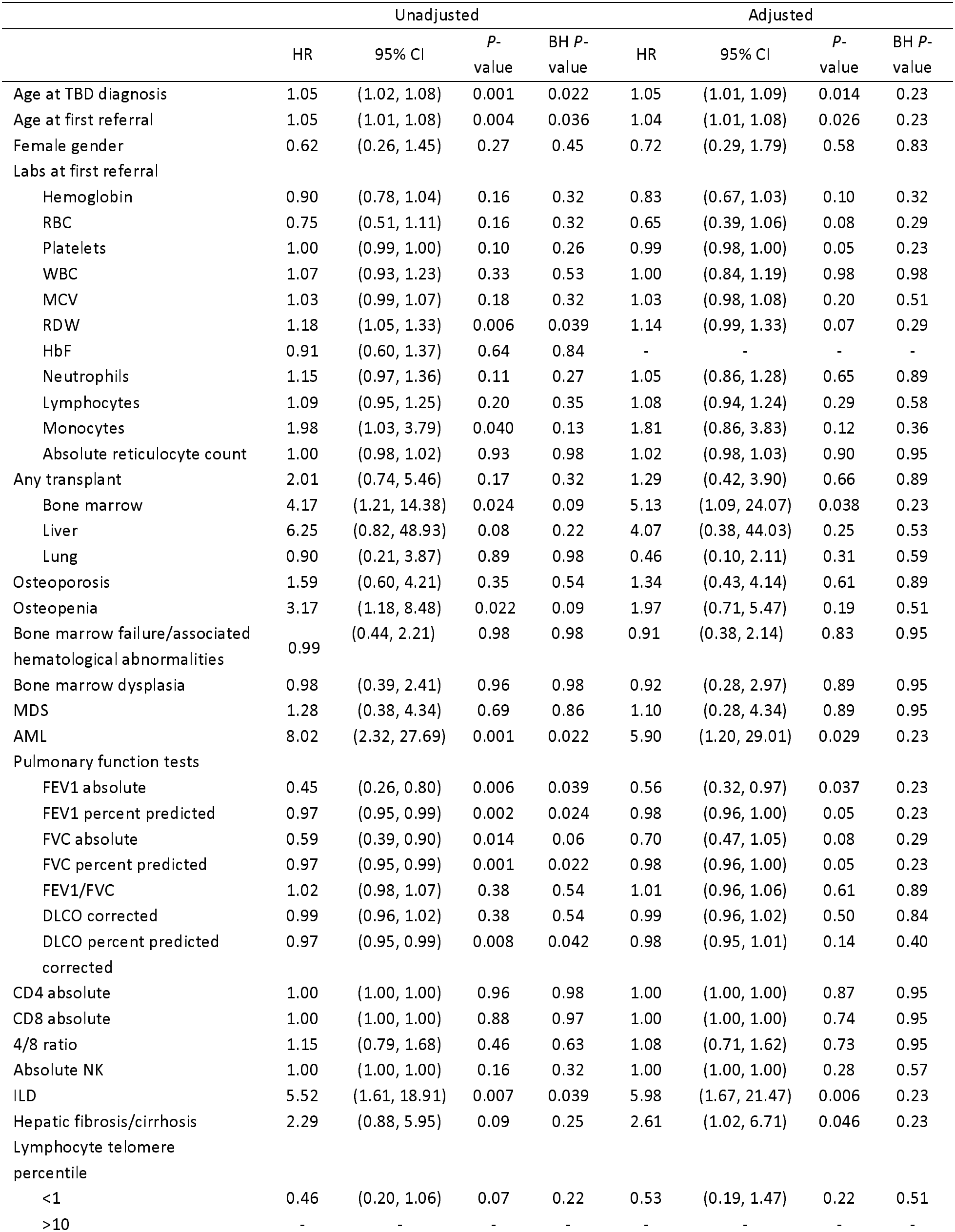
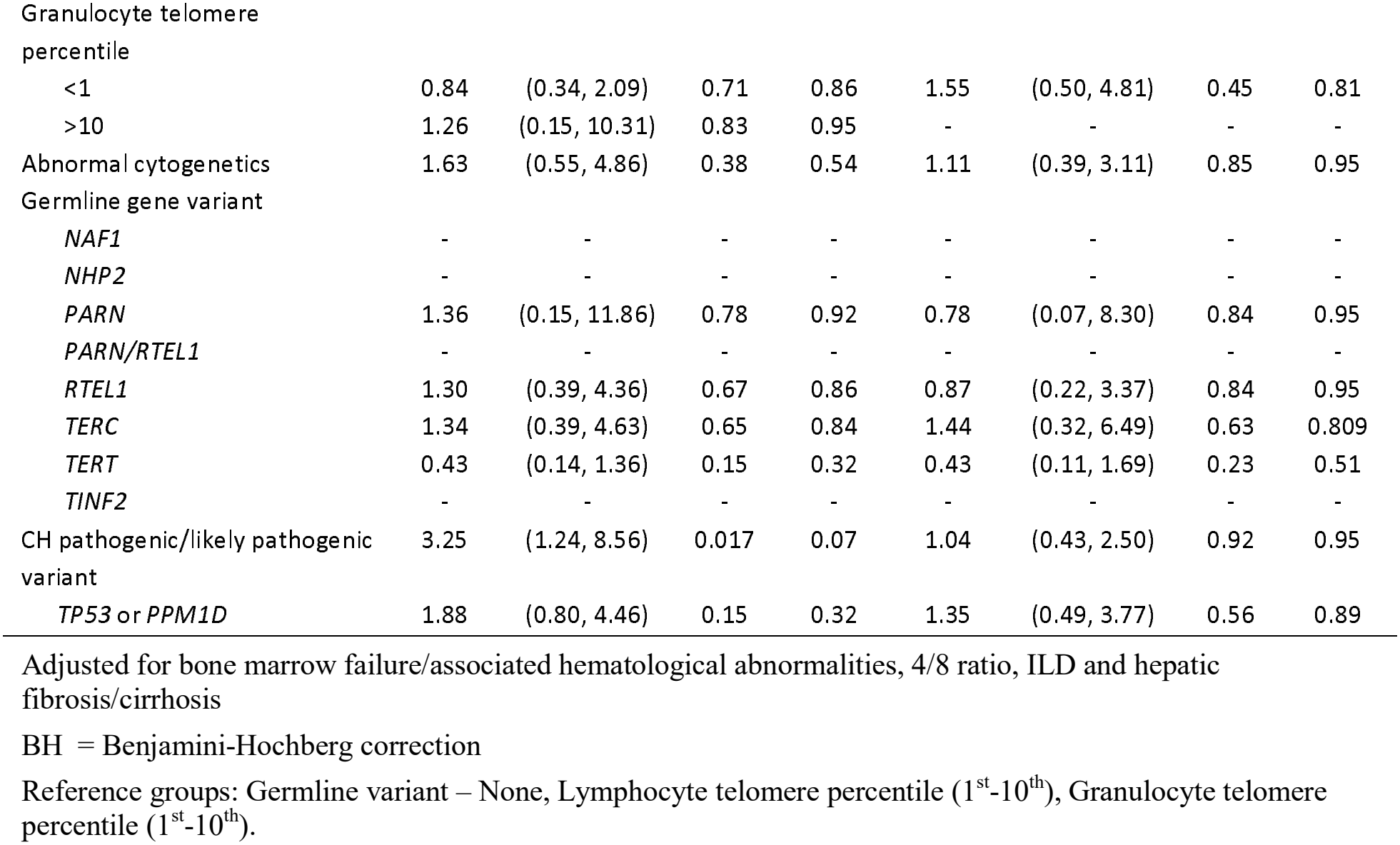
Multiple imputation sensitivity analyses to identify prognostic factors and mortality via Cox proportional hazards regression.

|  | Unadjusted |  |  |  | Adjusted |  |  |  |
|  | HR | 95% CI | *P*-value | BH *P*-value | HR | 95% CI | *P*-value | BH *P*-value |
|---|---|---|---|---|---|---|---|---|
| Age at TBD diagnosis | 1.05 | (1.02, 1.08) | 0.001 | 0.022 | 1.05 | (1.01, 1.09) | 0.014 | 0.23 |
| Age at first referral | 1.05 | (1.01, 1.08) | 0.004 | 0.036 | 1.04 | (1.01, 1.08) | 0.026 | 0.23 |
| Female gender | 0.62 | (0.26, 1.45) | 0.27 | 0.45 | 0.72 | (0.29, 1.79) | 0.58 | 0.83 |
| Labs at first referral |  |  |  |  |  |  |  |  |
| Hemoglobin | 0.90 | (0.78, 1.04) | 0.16 | 0.32 | 0.83 | (0.67, 1.03) | 0.10 | 0.32 |
| RBC | 0.75 | (0.51, 1.11) | 0.16 | 0.32 | 0.65 | (0.39, 1.06) | 0.08 | 0.29 |
| Platelets | 1.00 | (0.99, 1.00) | 0.10 | 0.26 | 0.99 | (0.98, 1.00) | 0.05 | 0.23 |
| WBC | 1.07 | (0.93, 1.23) | 0.33 | 0.53 | 1.00 | (0.84, 1.19) | 0.98 | 0.98 |
| MCV | 1.03 | (0.99, 1.07) | 0.18 | 0.32 | 1.03 | (0.98, 1.08) | 0.20 | 0.51 |
| RDW | 1.18 | (1.05, 1.33) | 0.006 | 0.039 | 1.14 | (0.99, 1.33) | 0.07 | 0.29 |
| HbF | 0.91 | (0.60, 1.37) | 0.64 | 0.84 | - | - | - | - |
| Neutrophils | 1.15 | (0.97, 1.36) | 0.11 | 0.27 | 1.05 | (0.86, 1.28) | 0.65 | 0.89 |
| Lymphocytes | 1.09 | (0.95, 1.25) | 0.20 | 0.35 | 1.08 | (0.94, 1.24) | 0.29 | 0.58 |
| Monocytes | 1.98 | (1.03, 3.79) | 0.040 | 0.13 | 1.81 | (0.86, 3.83) | 0.12 | 0.36 |
| Absolute reticulocyte count | 1.00 | (0.98, 1.02) | 0.93 | 0.98 | 1.02 | (0.98, 1.03) | 0.90 | 0.95 |
| Any transplant | 2.01 | (0.74, 5.46) | 0.17 | 0.32 | 1.29 | (0.42, 3.90) | 0.66 | 0.89 |
| Bone marrow | 4.17 | (1.21, 14.38) | 0.024 | 0.09 | 5.13 | (1.09, 24.07) | 0.038 | 0.23 |
| Liver | 6.25 | (0.82, 48.93) | 0.08 | 0.22 | 4.07 | (0.38, 44.03) | 0.25 | 0.53 |
| Lung | 0.90 | (0.21, 3.87) | 0.89 | 0.98 | 0.46 | (0.10, 2.11) | 0.31 | 0.59 |
| Osteoporosis | 1.59 | (0.60, 4.21) | 0.35 | 0.54 | 1.34 | (0.43, 4.14) | 0.61 | 0.89 |
| Osteopenia | 3.17 | (1.18, 8.48) | 0.022 | 0.09 | 1.97 | (0.71, 5.47) | 0.19 | 0.51 |
| Bone marrow failure/associated hematological abnormalities | 0.99 | (0.44, 2.21) | 0.98 | 0.98 | 0.91 | (0.38, 2.14) | 0.83 | 0.95 |
| Bone marrow dysplasia | 0.98 | (0.39, 2.41) | 0.96 | 0.98 | 0.92 | (0.28, 2.97) | 0.89 | 0.95 |
| MDS | 1.28 | (0.38, 4.34) | 0.69 | 0.86 | 1.10 | (0.28, 4.34) | 0.89 | 0.95 |
| AML | 8.02 | (2.32, 27.69) | 0.001 | 0.022 | 5.90 | (1.20, 29.01) | 0.029 | 0.23 |
| Pulmonary function tests |  |  |  |  |  |  |  |  |
| FEV1 absolute | 0.45 | (0.26, 0.80) | 0.006 | 0.039 | 0.56 | (0.32, 0.97) | 0.037 | 0.23 |
| FEV1 percent predicted | 0.97 | (0.95, 0.99) | 0.002 | 0.024 | 0.98 | (0.96, 1.00) | 0.05 | 0.23 |
| FVC absolute | 0.59 | (0.39, 0.90) | 0.014 | 0.06 | 0.70 | (0.47, 1.05) | 0.08 | 0.29 |
| FVC percent predicted | 0.97 | (0.95, 0.99) | 0.001 | 0.022 | 0.98 | (0.96, 1.00) | 0.05 | 0.23 |
| FEV1/FVC | 1.02 | (0.98, 1.07) | 0.38 | 0.54 | 1.01 | (0.96, 1.06) | 0.61 | 0.89 |
| DLCO corrected | 0.99 | (0.96, 1.02) | 0.38 | 0.54 | 0.99 | (0.96, 1.02) | 0.50 | 0.84 |
| DLCO percent predicted corrected | 0.97 | (0.95, 0.99) | 0.008 | 0.042 | 0.98 | (0.95, 1.01) | 0.14 | 0.40 |
| CD4 absolute | 1.00 | (1.00, 1.00) | 0.96 | 0.98 | 1.00 | (1.00, 1.00) | 0.87 | 0.95 |
| CD8 absolute | 1.00 | (1.00, 1.00) | 0.88 | 0.97 | 1.00 | (1.00, 1.00) | 0.74 | 0.95 |
| 4/8 ratio | 1.15 | (0.79, 1.68) | 0.46 | 0.63 | 1.08 | (0.71, 1.62) | 0.73 | 0.95 |
| Absolute NK | 1.00 | (1.00, 1.00) | 0.16 | 0.32 | 1.00 | (1.00, 1.00) | 0.28 | 0.57 |
| ILD | 5.52 | (1.61, 18.91) | 0.007 | 0.039 | 5.98 | (1.67, 21.47) | 0.006 | 0.23 |
| Hepatic fibrosis/cirrhosis | 2.29 | (0.88, 5.95) | 0.09 | 0.25 | 2.61 | (1.02, 6.71) | 0.046 | 0.23 |
| Lymphocyte telomere percentile |  |  |  |  |  |  |  |  |
| <1 | 0.46 | (0.20, 1.06) | 0.07 | 0.22 | 0.53 | (0.19, 1.47) | 0.22 | 0.51 |
| >10 | - | - | - | - | - | - | - | - |
| Granulocyte telomere percentile |  |  |  |  |  |  |  |  |
| <1 | 0.84 | (0.34, 2.09) | 0.71 | 0.86 | 1.55 | (0.50, 4.81) | 0.45 | 0.81 |
| >10 | 1.26 | (0.15, 10.31) | 0.83 | 0.95 | - | - | - | - |
| Abnormal cytogenetics | 1.63 | (0.55, 4.86) | 0.38 | 0.54 | 1.11 | (0.39, 3.11) | 0.85 | 0.95 |
| Germline gene variant |  |  |  |  |  |  |  |  |
| *NAF1* | - | - | - | - | - | - | - | - |
| *NHP2* | - | - | - | - | - | - | - | - |
| *PARN* | 1.36 | (0.15, 11.86) | 0.78 | 0.92 | 0.78 | (0.07, 8.30) | 0.84 | 0.95 |
| *PARN/RTEL1* | - | - | - | - | - | - | - | - |
| *RTEL1* | 1.30 | (0.39, 4.36) | 0.67 | 0.86 | 0.87 | (0.22, 3.37) | 0.84 | 0.95 |
| *TERC* | 1.34 | (0.39, 4.63) | 0.65 | 0.84 | 1.44 | (0.32, 6.49) | 0.63 | 0.809 |
| *TERT* | 0.43 | (0.14, 1.36) | 0.15 | 0.32 | 0.43 | (0.11, 1.69) | 0.23 | 0.51 |
| *TINF2* | - | - | - | - | - | - | - | - |
| CH pathogenic/likely pathogenic variant | 3.25 | (1.24, 8.56) | 0.017 | 0.07 | 1.04 | (0.43, 2.50) | 0.92 | 0.95 |
| *TP53* or *PPM1D* | 1.88 | (0.80, 4.46) | 0.15 | 0.32 | 1.35 | (0.49, 3.77) | 0.56 | 0.89 |

Adjusted for bone marrow failure/associated hematological abnormalities, 4/8 ratio, ILD and hepatic fibrosis/cirrhosis
BH = Benjamini-Hochberg correction
Reference groups: Germline variant – None, Lymphocyte telomere percentile (1<sup>st</sup>-10<sup>th</sup>), Granulocyte telomere percentile (1<sup>st</sup>-10<sup>th</sup>).

When TBD patients with ILD were compared to those without, TBD-ILD patients were older (*P*<0.0001) with a male preponderance (*P*=0.048), relatively longer LTL (*P*=0.01), and no association with any germline or somatic genetic alterations **(Supplementary table 9).**

In the external validation cohort (n=53), there were 38 (72%) males, with a median age of 51 years (IQR: 33-62). Telomere length in lymphocytes (evaluated in 49 patients) was very low (<1st percentile) in 38 (72%) patients and low (1st–10th percentile) in 11 (21%) patients). Germline variant in a TBD-associated gene was detected in 41 of 45 (91%) evaluated patients, of which *TERT* (n=13), *TERC* (n=12), and *RTEL1* (n=7) were the most frequently involved genes **(Supplementary Table 10)** consistent with the discovery cohort. At a median follow-up of 4 years (95% CI 3–5), 22 (42%) deaths occurred. The Kaplan–Meier estimate of median TCOS was 5 years (95% CI 3-14). In this cohort, 34 patients developed or presented with ILD. Patients with ILD had worse TCOS than those without ILD [HR 3.1, (95% CI: 1.01-9.21), median, 4 years (95% CI, 3-14) vs not reached; **figure 2E**].

**Figure 1:**
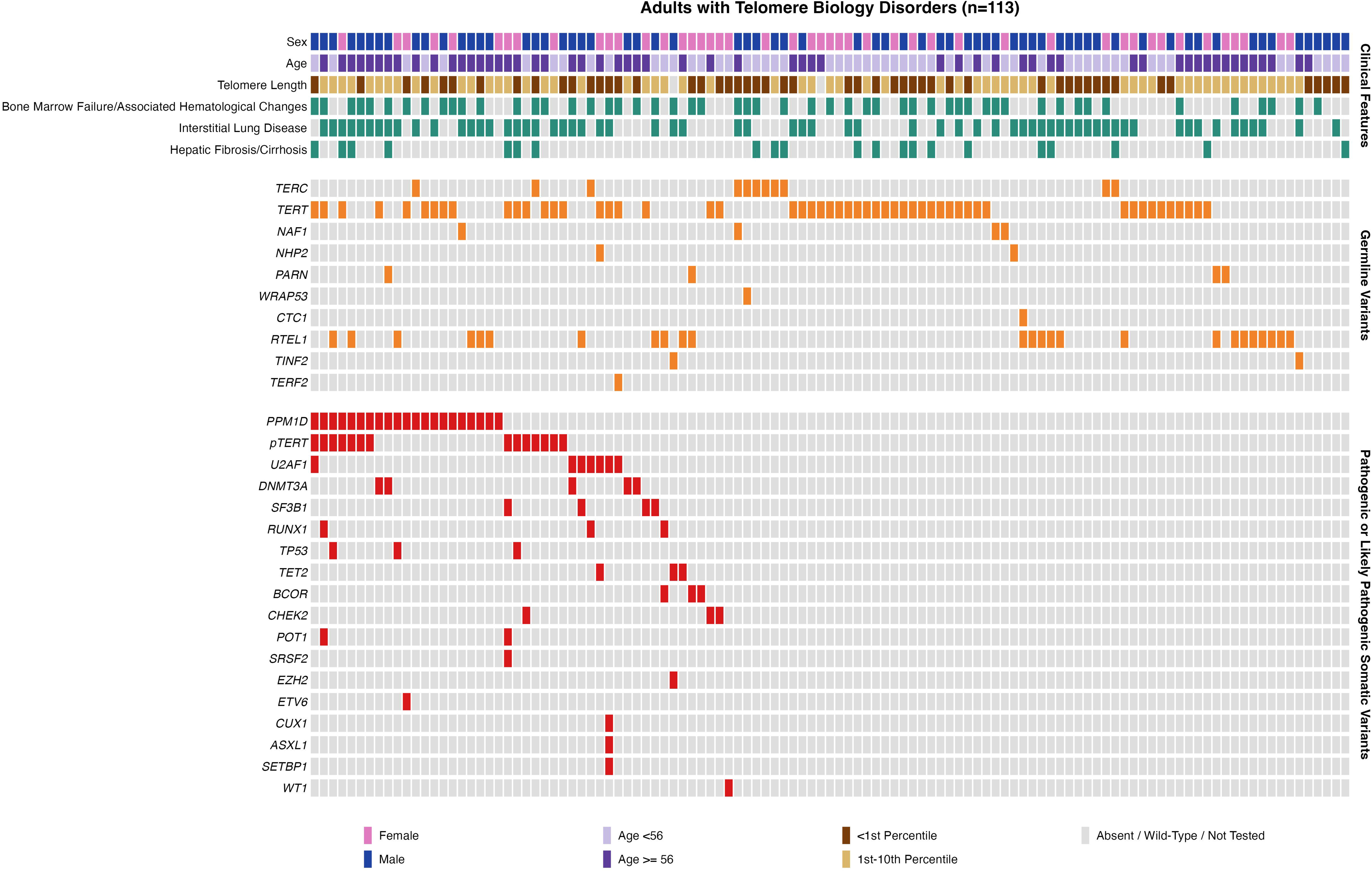
Clinical and genetic landscape of adults with telomere biology disorders. Integrated heatmap showing demographic characteristics, telomere length in lymphocytes, clinical features, and germline and somatic variants in 113 adult patients with telomere biology disorders (TBDs). Each column represents an individual patient, with patient order maintained across all rows. The upper panel displays sex, age at diagnosis categorized as <56 or ≥56 years, telomere length categorized as <1st or 1st–10th percentile, and the presence of bone marrow failure/associated hematological abnormalities, interstitial lung disease, and hepatic fibrosis/cirrhosis. The middle and lower panels show detected germline variants (orange) and somatic pathogenic/likely pathogenic variants (red), respectively, in the indicated genes or loci.

**Figure 2.**
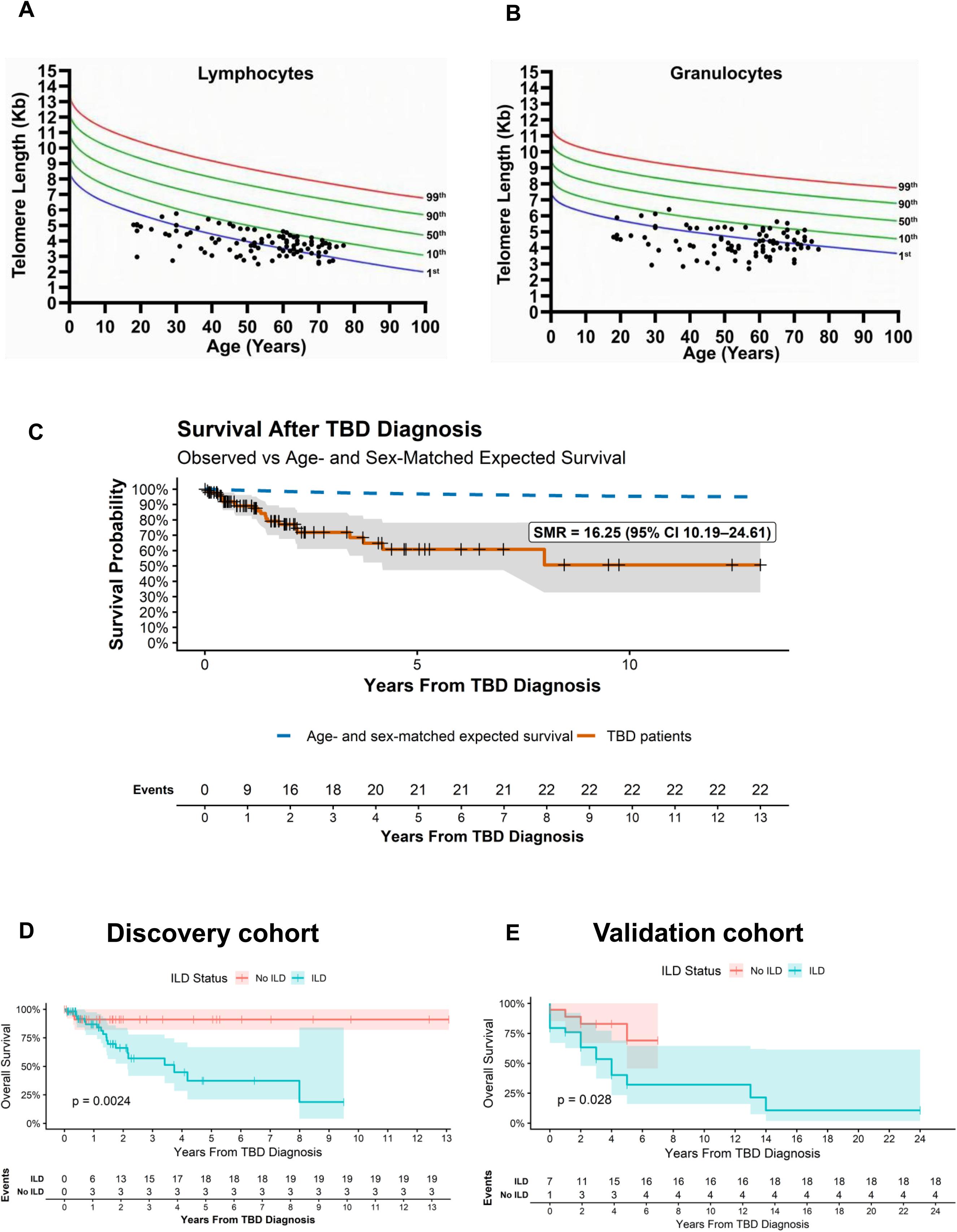
Telomere length and survival outcomes in adults with telomere biology disorders. (A, B) Lymphocyte (A) and granulocyte (B) telomere lengths plotted against age. Black circles represent individual patient measurements; reference curves indicate the age-specific 1st, 10th, 50th, 90th, and 99th percentiles. Telomere length is expressed in kilobases (kb). (C) Observed survival after telomere biology disorder (TBD) diagnosis in the discovery cohort (solid line) compared with age-, sex-, and calendar-year matched expected survival (dashed line). The standardized mortality ratio (SMR) was 16.25 (95% confidence interval [CI], 10.19–24.61) in the transplant-censored adult TBD population. (D, E) Kaplan–Meier estimates of transplant-censored overall survival from TBD diagnosis stratified by the presence of interstitial lung disease (ILD) in the discovery cohort (D) and the validation cohort (E). Patients with ILD had a lower survival estimate than those without ILD in both cohorts (*P*=0.0024 and *P*=0.028, respectively). Shaded areas indicate 95% CIs, tick marks indicate censored events, and tables beneath the plots show cumulative events.

Exploratory CALIPER analysis included 94 CT examinations from 53 patients. Several quantitative measures were associated with ILD, including restrictive-pattern burden, calculated lung volume, and vascular-related structure volume **(Supplementary Tables 11-12)**. Longitudinally, normal and total lung volumes decreased with ILD progression **(Supplementary Table 13).** Higher restrictive-pattern burden, higher vascular-related structure volume and lower normal lung volume were associated with mortality in univariable analyses; after adjustment for age, only normal lung volume remained associated with survival **(Supplementary Tables 14-15)**. Together, these exploratory findings suggest that quantitative CT assessment may complement the characterization and longitudinal evaluation of pulmonary involvement in adults with TBD.

## DISCUSSION

Telomere biology disorder (TBD) in adulthood represents a clinically and genetically distinct entity characterized by heterogeneous, multisystem involvement. Several institutional cohorts have described clinical outcomes and phenotypic and genetic associations in adults with TBD. Despite the limitations of referral and ascertainment bias inherent to single-institution cohorts, the natural history of adults with TBD remains incompletely defined, particularly with respect to the magnitude of excess mortality relative to the general population and clinical factors associated with survival. Establishing natural history and mortality benchmarks provides an important framework against which outcomes from ongoing and future interventional trials in TBD can be evaluated.

In this observational study of 113 clinically and genetically characterized adults with TBD, we demonstrate excess mortality relative to the general population and identify ILD as the most consistent adverse prognostic factor. The association of ILD with mortality was observed in the discovery cohort, remained of similar magnitude after multivariable adjustment in the multiple-imputation sensitivity analysis, and was reproduced in an independent external cohort.

Importantly, the association between pulmonary fibrosis and mortality was also preserved in a competing-risk analysis that treated organ transplantation as a competing event, supporting the robustness of the pulmonary survival signal across alternative analytic approaches. Progressive ILD was also the most frequent cause of death. Although adjusted associations did not retain statistical significance after correction for multiple comparisons, the consistency in effect estimates across complementary analytic approaches supports pulmonary involvement as an important factor associated with adverse outcomes in adults with TBD. These findings underscore TBD as a multisystemic disorder in which prognosis may be driven by pattern and severity of organ involvement rather than germline genetic subtypes. More recently, several studies have examined the clonal landscape of TBDs, highlighting recurrent somatic alterations involving DNA damage response pathway genes such as *PPM1D*, *TP53*, and *ATM*; variants in the *TERT* promoter; and spliceosome genes, including the recurrent *U2AF1*^S34F^ variant.^22–25^ Their associations with myeloid malignancies and their influence on clinical outcomes remain incompletely defined.

Prior studies have provided important insights into the clinical spectrum and outcomes of TBD, although differences in age, genetic architecture, and referral populations complicate comparisons across cohorts. A prospective National Cancer Institute cohort of 231 patients with TBD, comprising a predominantly pediatric and young adult population (median age, 19.4 years), reported a median overall survival of 52.8 years (95% CI, 45.5-57.6 years), with significantly longer survival among patients with autosomal dominant disease compared with those with autosomal or X-linked recessive disease and *TINF2*-associated disease.^3^ In contrast, our cohort was substantially older (median age of 56 years) and had a lower prevalence of P/LP *TINF2* variants (2%), reflecting the distinct genetic and phenotypic spectrum of adult-diagnosed TBD.

We previously reported that multiorgan involvement was associated with inferior survival in a predominantly adult cohort of individuals with short telomeres.^2^ The present study extends these observations in a more rigorously defined adult TBD population. Consistent with our findings, the Aachen registry reported a trend toward inferior survival among adults with TBD and interstitial lung disease^26^, while other institutional cohorts have characterized specific hematologic and pulmonary manifestations of adults with TBD.^8^ Consistent with the adverse prognostic impact of pulmonary involvement observed in our study, shorter telomere length has been associated with inferior transplant-free survival in patients with idiopathic pulmonary fibrosis, independent of age, sex, forced vital capacity, and diffusing capacity, with replication across independent cohorts.^27^ A French cohort of 127 genetically confirmed TBD patients demonstrated an association of older age and high-risk myeloid malignancies with adverse outcomes.^17^ Hepatic involvement is also increasingly recognized as an important component of TBD natural history.^28–30^ Our findings confirm these observations but also benchmark relative survival, assess prognostic associations with adverse survival, and validate the primary prognostic observation in an external cohort. Exploratory CALIPER analysis demonstrated associations between quantitative CT measures and ILD presence and progression. However, associations with survival were attenuated after adjustment for age, and these findings require external validation before quantitative CT can be used for prognostic risk stratification.

Our study has certain limitations. Although this is a relatively well characterized cohort, the numbers of deaths and duration of follow-up were limited, which constrained multivariable modeling. Both the discovery and validation cohorts are derived from tertiary referral centers which may enrich patients with a more severe multisystemic disease and may not be reflective of the general population. Despite these limitations, the study offers unique insights into natural history and prognostic factors associated with adverse survival in adult TBD patients.

## CONCLUSIONS

TBD diagnosed in adulthood is associated with excess mortality relative to the general population. Pulmonary disease (ILD) is the most consistent prognostic factor associated with adverse survival. These findings support early recognition and longitudinal pulmonary surveillance as central components of clinical management for adult patients with TBD.

## AUTHOR CONTRIBUTORS

AAM designed and supervised the study. MMP contributed substantially to study design and cohort assembly. AF and EMC contributed substantially to study design and data collection. MAF performed a part of the data collection. AML performed the statistical analyses. MZ contributed to data interpretation and designing of figures. DS and BJ performed the CALIPER analyses and contributed to data interpretation. YK, SS, ACZ, KTV, LO, KBM, TK, ALD, JLR, DAS, PSK, AYJ, and CCK contributed patients and assisted with data interpretation. TLL and CMF performed genetic analyses. AZ, CMS, and DVB provided the external validation cohort and contributed to its analysis and interpretation. All authors participated in drafting or critically revising the manuscript, had access to the data, and accept responsibility for the integrity of the work. AF and AAM accessed and verified the underlying data.

## DATA SHARING

For original data, please contact corresponding author(s). De-identified data will be made available to investigators from academic institutions after appropriate regulatory approvals.

## Data Availability

For original data, please contact corresponding author(s).

## ACKNOWLEDGEMENTS

Authors acknowledge support from Mayo Clinic Division of Hematology and Center for Individualized Medicine in establishing the telomere biology disorders clinic. Division of Pulmonary, Critical Care, Allergy and Sleep Medicine at Mayo Clinic is acknowledged for supporting statistical analysis by A.M.L. A.A.M was supported by American Cancer Society Clinician Scientist Development Grant (CSDG-23-1020347-01-IBCD) and Mayo Clinic Center for Clinical and Translational Science Grand Forks Endowed Clinician Career Development Award. Authors also acknowledge the patients and their families in participating in and consenting to research studies.

