## Supplemental File for "Natural history and prognostic factors in adults with telomere biology disorders"

### **Supplementary Table 1**: **Genetic testing performed in the patients described in this manuscript with the list of TBD-related genes included in each test.**

| **Gene** | **GeneDX custom panel** | **Invitae custom panel** | **TELDP**  **(Mayo Clinic)** | **Prevention Genetics custom panel** | **Variantx custom panel** | **NGSHM (Mayo Clinic)** | **TBD-CH research panel** | **Whole Genome Sequencing** |
| --- | --- | --- | --- | --- | --- | --- | --- | --- |
| ***ACD*** | X | X | X | X | X |  | X | X |
| ***CTC1*** | X | X | X | X | X |  | X | X |
| ***DKC1*** | X | X | X | X | X |  | X | X |
| ***NAF1*** | X | X | X | X | X |  | X | X |
| ***NHP2*** | X | X | X | X | X |  | X | X |
| ***NOP10*** | X | X | X | X | X |  | X | X |
| ***PARN*** | X | X | X | X | X |  | X | X |
| ***POT1*** | X | X | X | X | X |  | X | X |
| ***RPA1*** | X | X | X | X | X |  | X | X |
| ***RTEL1*** | X | X | X | X | X |  | X | X |
| ***STN1*** | X | X | X | X | X |  | X | X |
| ***TERC*** | X | X | X | X | X |  | X | X |
| ***TERF1*** | X | X |  | X | X |  | X | X |
| ***TERF2*** | X | X |  | X | X |  | X | X |
| ***TERT*** | X | X | X | X | X | X | X | X |
| ***TINF2*** | X | X | X | X | X |  | X | X |
| ***USB1*** | X | X | X | X | X |  | X | X |
| ***WRAP53*** | X | X | X | X | X |  | X | X |
| ***ZCCHC8*** | X | X | X | X | X |  | X | X |

### **Supplementary Table 2**: **Variants in telomere biology disorder-associated genes in study participants. All classifications were done following standard ACMG/AMP criteria in a clinical setting.**

| Gene | Zygosity | cDNA change | AA change | functional classification | ACMG Classification | # of addected families in this cohort |
| --- | --- | --- | --- | --- | --- | --- |
| *CTC1* | Heterozygous | c.2506T>C | p.Ser836Pro | Missense | VUS | 1 |
| *NAF1* | Heterozygous | c.1478A>C | p.Tyr493Ser | Missense | VUS | 1 |
| *NAF1* | Heterozygous | c.764G>A | p.Arg255Gln | Missense | VUS | 1 |
| *NAF1* | Heterozygous | c.172G>A | p.Glu58Lys | Missense | VUS | 1 |
| *NAF1* | Heterozygous | c.392C>T | p.Ser131Leu | Missense | VUS | 1 |
| *NHP2* | Heterozygous | c.459_460del | p.Ter154RextX29 | Out of frame Deletion | VUS | 1 |
| *NHP2* | Heterozygous | c.394C>T | p.His132Tyr | Missense | VUS | 1 |
| *PARN* | Heterozygous | c.466G>T | p.Ala156Ser | Missense | VUS | 1 |
| *PARN* | Heterozygous | c.709C>T | p.Arg237Ter | Stop gained | Pathogenic | 1 |
| *PARN* | Heterozygous | c.325C>T | p.Gln109Ter | Stop gained | Likely Pathogenic | 1 |
| *PARN* | Heterozygous | c.657G>C | p.Trp219Cys | Missense | VUS | 1 |
| *RTEL1* | Heterozygous | Exon 8 | p.? | Out of frame Deletion | Pathogenic | 1 |
| *RTEL1* | Heterozygous | c.1030+2dup | p.? | Splice region | Pathogenic | 4 |
| *RTEL1* | Heterozygous | c.1668-1G>A | p.? | Splice region | pathogenic | 1 |
| *RTEL1* | Heterozygous | c.2132C>T | p.Ala711Val | Missense | VUS | 1 |
| *RTEL1* | Heterozygous | c.2809G>C | p.Ala937Pro | Missense | VUS | 1 |
| *RTEL1* | Heterozygous | c.3028C>T | p.Arg1010Ter | Stop gained | Pathogenic | 1 |
| *RTEL1* | Heterozygous | c.3203G>A | p.Arg1068His | Missense | VUS | 1 |
| *RTEL1* | Heterozygous | c.3791G>A | p.Arg1264His | Missense | Pathogenic | 2 |
| *RTEL1* | Heterozygous | c.1649G>A | p.Arg550His | Missense | VUS | 1 |
| *RTEL1* | Heterozygous | c.2051G>A | p.Arg684Gln | Missense | VUS | 1 |
| *RTEL1* | Heterozygous | c.2284C>T | p.Arg762Trp | Missense | VUS | 1 |
| *RTEL1* | Heterozygous | c.2869C>T | p.Arg957Trp | Missense | VUS | 1 |
| *RTEL1* | Heterozygous | c.2992C>T | p.Arg998Ter | Stop gained | Pathogenic | 1 |
| *RTEL1* | Heterozygous | c.658G>A | p.Asp220Asn | Missense | VUS | 1 |
| *RTEL1* | Heterozygous | c.530_531del | p.Gln177Argfs*3 | Out of frame Deletion | Pathogenic | 1 |
| *RTEL1* | Heterozygous | c.101A>G | p.Gln34Arg | Missense | VUS | 1 |
| *RTEL1* | Heterozygous | c.2219_2227del | p.His740_Ile742del | In frame Deletion | Pathogenic | 1 |
| *RTEL1* | Heterozygous | c.2291_2299del | p.His764_Ile766del | In frame Deletion | Pathogenic | 2 |
| *RTEL1* | Heterozygous | c.3178G>A | p.Val1060Met | Missense | VUS | 1 |
| *TERC* | Heterozygous | n.110_113del | N/A | Out of frame Deletion | Pathogenic | 1 |
| *TERC* | Heterozygous | n.246G>A | N/A | Missense | VUS | 1 |
| *TERC* | Heterozygous | n.291T>G | N/A | Missense | VUS | 1 |
| *TERC* | Heterozygous | n.313C>T | N/A | Missense | VUS | 1 |
| *TERC* | Heterozygous | n.355G>T | N/A | Missense | VUS | 1 |
| *TERC* | Heterozygous | n.35C>A | N/A | Missense | VUS | 2 |
| *TERC* | Heterozygous | n.410C>G | N/A | Missense | VUS | 1 |
| *TERC* | Heterozygous | n.54_57del | N/A | Out of frame Deletion | Pathogenic | 1 |
| *TERC* | Heterozygous | n.90C>A | N/A | Missense | VUS | 1 |
| *TERC* | Heterozygous | n.19C>T | N/A | Missense | VUS | 1 |
| *TERF2* | Heterozygous | c.1492G>A | p.Glu498Lys | Missense | VUS | 1 |
| *TERT* | Heterozygous | c.1770-2A>G | p.? | Splice region | Pathogenic | 1 |
| *TERT* | Heterozygous | c.2130+1G>C | p.? | Splice region | Pathogenic | 2 |
| *TERT* | Heterozygous | c.2582+7C>A | p.? | Splice region | VUS | 1 |
| *TERT* | Heterozygous | c.320_328del | p.Ala107_Gly109del | In frame Deletion | VUS | 1 |
| *TERT* | Compound Het | c.863C>T | p.Ala288Val | Missense | VUS | 1 |
| *TERT* | Heterozygous | c.2147C>T | p.Ala716Val | Missense | Pathogenic | 1 |
| *TERT* | Heterozygous | c.3257G>A | p.Arg1086His | Missense | VUS | 1 |
| *TERT* | Heterozygous | c.1730G>A | p.Arg577Gln | Missense | VUS | 1 |
| *TERT* | Heterozygous | c.1795C>T | p.Arg599Trp | Missense | VUS | 2 |
| *TERT* | Heterozygous | c.1864C>T | p.Arg622Cys | Missense | VUS | 1 |
| *TERT* | Heterozygous | c.1891C>T | p.Arg631Trp | Missense | Pathogenic | 1 |
| *TERT* | Compound Het | c.2071C>T | p.Arg691Cys | Missense | VUS | 2 |
| *TERT* | Heterozygous | c.2087G>C | p.Arg696Pro | Missense | VUS | 1 |
| *TERT* | Heterozygous | c.2092C>T | p.Arg698Trp | Missense | VUS | 1 |
| *TERT* | Heterozygous | c.2320C>T | p.Arg774Ter | Stop gained | Pathogenic | 1 |
| *TERT* | Heterozygous | c.2812C>T | p.Arg938Trp | Missense | VUS | 1 |
| *TERT* | Compound Het | c.2152G>A | p.Asp718Asn | Missense | VUS | 1 |
| *TERT* | Heterozygous | c.3187G>A | p.Gly1063Ser | Missense | Pathogenic | 1 |
| *TERT* | Compound Het | c.3158G>A | p.Gly1053Glu | Missense | VUS | 2 |
| *TERT* | Heterozygous | c.1885G>A | p.Gly629Arg | Missense | VUS | 1 |
| *TERT* | Heterozygous | c.2030G>A | p.Gly677Asp | Missense | VUS | 5 |
| *TERT* | Heterozygous | c.2794G>A | p.Gly932Ser | Missense | VUS | 1 |
| *TERT* | Heterozygous | c.887A>C | p.His296Pro | Missense | VUS | 2 |
| *TERT* | Heterozygous | c.1765A>C | p.Ile589Leu | Missense | VUS | 1 |
| *TERT* | Heterozygous | c.1490T>G | p.Leu497Arg | Missense | VUS | 1 |
| *TERT* | Heterozygous | c.2591T>C | p.Leu864Pro | Missense | Pathogenic | 1 |
| *TERT* | Heterozygous | c.290T>G | p.Leu97Arg | Missense | VUS | 2 |
| *TERT* | Heterozygous | c.2546T>C | p.Met849Thr | Missense | VUS | 1 |
| *TERT* | Heterozygous | c.3362C>T | p.Pro1121Leu | Missense | VUS | 2 |
| *TERT* | Heterozygous | c.1108C>T | p.Pro370Ser | Missense | VUS | 1 |
| *TERT* | Heterozygous | c.2110C>T | p.Pro704Ser | Missense | Pathogenic | 2 |
| *TERT* | Heterozygous | c.2768C>T | p.Pro923Leu | Missense | Pathogenic | 2 |
| *TERT* | Heterozygous | c.383C>T | p.Thr128Ile | Missense | Likely pathogenic | 1 |
| *TERT* | Heterozygous | c.76A>G | p.Thr26Ala | Missense | VUS | 1 |
| *TERT* | Heterozygous | c.1691C>T | p.Thr564Met | Missense | VUS | 1 |
| *TERT* | Heterozygous | c.2515_2533del | p.Thr839Afs*29 | Out of frame Deletion | Pathogenic | 1 |
| *TERT* | Heterozygous | c.2836T>C | p.Tyr946His | Missense | VUS | 2 |
| *TERT* | Heterozygous | c.508G>A | p.Val170Met | Missense | Pathogenic | 1 |
| *TERT* | Heterozygous | c.115del | p.Val39Cysfs*39 | Out of frame Deletion | Pathogenic | 1 |
| *TERT* | Heterozygous | c.1990G>A | p.Val664Met | Missense | VUS | 1 |
| *TERT* | Heterozygous | c.2081T>A | p.Val694Glu | Missense | VUS | 1 |
| *TINF2* | Heterozygous | c.891_892ins | p.Gln298Leufs*7 | Out of frame Insertion | Pathogenic | 2 |
| *WRAP53* | Heterozygous | c.919C>T | p.Arg307Trp | Missense | VUS | 1 |

### **Supplementary Table 3**: **Pathogenic or likely pathogenic somatic variants identified in this cohort by ACMG criteria and predicted to lead to clonal hematopoiesis in the context of telomere biology disorders. Mean variant allele frequency and standard deviation are shown for recurrent variants, while a single value is indicated for variants observed once.**

| **GENE** | **cDNA CHANGE** | **AA CHANGE** | **FUNCTIONAL CLASSIFICATION** | **AVERAGE VAF (STANDARD DEVIATION)** | **# OF AFFECTED INDIVIDUALS IN THIS COHORT** |
| --- | --- | --- | --- | --- | --- |
| **ASXL1** | c.2077C>T | p.Arg693* | Stop gained | 27.6% | 1 |
| **BCOR** | c.4321C>T | p.Gln1441* | Stop gained | 34% | 1 |
| **BCOR** | c.4267C>T | p.Gln1423* | Stop gained | 0.90% | 1 |
| **BCOR** | c.2926C>T | p.Arg976* | Stop gained | 0.80% | 1 |
| **BCOR** | c.4270C>T | p.Gln1424* | Stop gained | 0.70% | 1 |
| **BCOR** | c.883_884del | p.Pro295fs | Out of frame Deletion | 0.70% | 1 |
| **BCOR** | c.3849del | p.Leu1284fs | Out of frame Deletion | 3.90% | 1 |
| **BCOR** | c.4524del | p.Trp1509fs | Out of frame Deletion | 3.30% | 1 |
| **BCOR** | c.3622del | p.Gln1208fs | Out of frame Deletion | 31.90% | 1 |
| **CHEK2** | c.433C>T | p.Arg145Trp | Missense | 33.30% | 1 |
| **CHEK2** | c.427C>T | p.His143Tyr | Missense | 1.40% | 1 |
| **CHEK2** | c.1420C>T | p.Arg474Cys | Missense | 2.10% | 1 |
| **CUX1** | c.1400T>G | p.Leu467* | Stop gained | 1.8% | 1 |
| **DNMT3A** | c.686_693del | p.Glu229Glyfs*21 | Out of frame Deletion | 1.80% | 1 |
| **DNMT3A** | c.972del | p.Thr325fs | Out of frame Deletion | 5.10% | 1 |
| **DNMT3A** | c.2379C>A | p.Tyr793* | Stop gained | 0.80% | 1 |
| **DNMT3A** | c.2401A>G | p.Met801Val | Missense | 1.50% | 1 |
| **DNMT3A** | c.2265dup | p.Glu756fs | Out of frame Insertion | 10.80% | 1 |
| **ETV6** | c.306dup | p.Arg103Serfs*9 | Out of frame Insertion | 6% | 1 |
| **EZH2** | c.1876G>A | p.Val626Met | Missense | 0.60% | 1 |
| **POT1** | c.1211G>T | p.Gly404Val | Missense | 38.30% | 1 |
| **POT1** | c.725A>G | p.Tyr242Cys | Missense | 28.80% | 1 |
| **PPM1D** | c.1224_1228del | p.Met409fs | Out of frame Deletion | 0.90% | 1 |
| **PPM1D** | c.1263_1264del | p.Leu422fs | Out of frame Deletion | 1.50% | 1 |
| **PPM1D** | c.1273dup | p.Asp425Glyfs*9 | Out of frame Insertion | 0.92% | 1 |
| **PPM1D** | c.1278del | p.Trp427Glyfs*4 | Out of frame Deletion | 1.80% | 1 |
| **PPM1D** | c.1358C>G | p.Ser453* | Stop gained | 0.90% | 1 |
| **PPM1D** | c.1372C>T | p.Arg458* | Stop gained | 1.60% | 1 |
| **PPM1D** | c.1380_1383del | p.Val461fs | Out of frame Deletion | 30.70% | 1 |
| **PPM1D** | c.1381del | p.Val461Serfs*4 | Out of frame Deletion | 0.90% | 1 |
| **PPM1D** | c.1384C>T | p.Gln462* | Stop gained | 3% | 1 |
| **PPM1D** | c.1384del | p.Gln462Lysfs*3 | Out of frame Deletion | 3% | 1 |
| **PPM1D** | c.1388del | p.Gly463Valfs*2 | Out of frame Deletion | 18% | 1 |
| **PPM1D** | c.1403C>G | p.Ser468* | Stop gained | 1.30% | 1 |
| **PPM1D** | c.1412del | p.Pro471Glnfs*12 | Out of frame Deletion | 0.20% | 1 |
| **PPM1D** | c.1414G>T | p.Glu472* | Stop gained | 0.20% | 1 |
| **PPM1D** | c.1429_1432del | p.Asn477fs | Out of frame Deletion | 0.50% | 1 |
| **PPM1D** | c.1437_1442del | p.Lys480_Ala481del | Deletion | 0.50% | 1 |
| **PPM1D** | c.1440_1456del | p.Lys480Asnfs*3 | Out of frame Deletion | 0.30% | 1 |
| **PPM1D** | c.1440_1458del | p.Lys480fs | Out of frame Deletion | 5.40% | 1 |
| **PPM1D** | c.1440del | p.Ala481Phefs*2 | Out of frame Deletion | 1.0% | 1 |
| **PPM1D** | c.1440dup | p.Ala481Serfs*8 | Out of frame Insertion | 4.3% (3.7%) | 2 |
| **PPM1D** | c.1441del | p.Ala481Profs*2 | Out of frame Deletion | 1.35% (1.0%) | 2 |
| **PPM1D** | c.1444dup | p.Leu482fs | Out of frame Insertion | 2.20% | 1 |
| **PPM1D** | c.1451del | p.Leu484fs | Out of frame Deletion | 2.10% | 1 |
| **PPM1D** | c.1451T>G | p.Leu484* | Stop gained | 1.5% (0.8%) | 2 |
| **PPM1D** | c.1465del | p.Ser489Leufs*2 | Out of frame Deletion | 0.80% | 1 |
| **PPM1D** | c.1528C>T | p.Gln510* | Stop gained | 2.20% | 1 |
| **PPM1D** | c.1547C>A | p.Ser516* | Stop gained | 31% | 1 |
| **PPM1D** | c.1602del | p.Phe534fs | Out of frame Deletion | 5.80% | 1 |
| **PPM1D** | c.1608del | p.Thr537Hisfs*2 | Out of frame Deletion | 3% | 1 |
| **PPM1D** | c.1654C>T | p.Arg552* | Stop gained | 0.80% | 1 |
| **PPM1D** | c.1711C>T | p.Gln571* | Stop gained | 0.20% | 1 |
| **PPM1D** | c.1714C>T | p.Arg572* | Stop gained | 1% (0.8%) | 2 |
| **TERT** | c.-57A>C | N/A | Promoter | 11.54% (6.9%) | 5 |
| **TERT** | c.-124C>T | N/A | Promoter | 12.56% (12.7%) | 8 |
| **TERT** | c.-146C>T | N/A | Promoter | 1.95% (0.8%) | 2 |
| **RUNX1** | c.602G>A | p.Arg201Gln | Missense | 14% | 1 |
| **RUNX1** | c.496C>T | p.Arg166* | Stop gained | 37.60% | 1 |
| **RUNX1** | c.329A>G | p.Lys110Arg | Missense | 3% | 1 |
| **SETBP1** | c.2608G>A | p.Gly870Ser | Missense | 27.3% | 1 |
| **SF3B1** | c.2225G>A | p.Gly742Asp | Missense | 3.27% (0.9%) | 2 |
| **SF3B1** | c.1996A>C | p.Lys666Gln | Missense | 3% | 1 |
| **SF3B1** | c.2098A>G | p.Lys700Glu | Missense | 20% | 1 |
| **SRSF2** | c.284C>A | p.Pro95His | Missense | 3% | 1 |
| **TET2** | c.3871T>C | p.Trp1291Arg | Missense | 0.20% | 1 |
| **TET2** | c.2031T>A | p.Cys677* | Stop gained | 0.60% | 1 |
| **TET2** | c.4259T>G | p.Leu1420* | Stop gained | 6% | 1 |
| **TET2** | c.3866del | p.Glu1289fs | Out of frame Deletion | 2% | 1 |
| **TP53** | c.423C>G | p.Cys141Trp | Missense | 0.40% | 1 |
| **TP53** | c.742C>T | p.Arg248Trp | Missense | 6.80% | 1 |
| **TP53** | c.376-2A>G | p.? | Splice region | 6.20% | 1 |
| **TP53** | c.1014C>T | p.Phe338Phe | Synonymous | 32.20% | 1 |
| **U2AF1** | c.101C>A | p.Ser34Tyr | Missense | 19.3% (17.7%) | 2 |
| **U2AF1** | c.101C>T | p.Ser34Phe | Missense | 15.4% (10.6%) | 5 |
| **WT1** | c.436_437ins | p.Asn146Argfs*75 | Out of frame Insertion | 8% | 1 |
| **WT1** | c.922_923ins | p.Pro308Argfs*74 | Out of frame Insertion | 9% | 1 |
| **WT1** | c.1181G>A | p.Arg394Gln | Missense | 8% | 1 |

### **Supplementary Table 4: Definitions of key clinical features used in the study.**

| **Clinical feature** | **Definition** |
| --- | --- |
| Interstitial lung disease | An umbrella term encompassing interstitial lung diseases characterized by pulmonary fibrosis, including idiopathic pulmonary fibrosis (IPF) and other fibrotic ILDs. Diagnoses were established according to the relevant international clinical practice guidelines and consensus statements (PMID: 24032382 and PMID: 30168753) |
| Cirrhosis/fibrosis | Evidence of liver fibrosis or cirrhosis on noninvasive liver imaging (MR elastography or Vibration-controlled transient elastography) |
| Portosinusoidal vascular disease | Evidence of noncirrhotic portosinusoidal vascular disorders on liver biopsy, with and without clinically-significant portal hypertension. |
| Bone marrow failure/associated hematological abnormalities | Persistent (≥3 months), unexplained cytopenias; abnormal bone marrow cellularity; macrocytosis; or elevated fetal hemoglobin. |
| Premature greying of hair | Onset of hair greying before 30 years of age. |
| Significant family history | A history of at least one TBD-associated clinical feature in one or more first-degree relatives. |

### **Supplementary Table 5: Assessing potential prognostic factors and cancer risk via Cox proportional hazards regression**

|  | Unadjusted | | | | Adjusted | | | |
| --- | --- | --- | --- | --- | --- | --- | --- | --- |
|  | HR | 95% CI | *P*-value | BH P-value | HR | 95% CI | *P*-value | BH *P*-value |
| Age at TBD diagnosis | 1.06 | (1.01, 1.11) | 0.029 | 0.26 | 1.03 | (0.88, 1.20) | 0.72 | 0.84 |
| Age at first referral | 1.06 | (1.01, 1.12) | 0.020 | 0.26 | 1.01 | (0.87, 1.19) | 0.86 | 0.93 |
| Female gender | 0.92 | (0.25, 3.43) | 0.90 | 0.92 | 0.36 | (0.03, 4.17) | 0.41 | 0.62 |
| Labs at referral |  |  |  |  |  |  |  |  |
| Hemoglobin | 0.89 | (0.70, 1.13) | 0.34 | 0.69 | 1.16 | (0.67, 2.01) | 0.60 | 0.80 |
| RBC | 0.64 | (0.32, 1.25) | 0.17 | 0.48 | 0.99 | (0.39, 2.47) | 0.98 | 0.98 |
| Platelets | 1.00 | (0.99, 1.01) | 0.48 | 0.82 | 0.99 | (0.98, 1.01) | 0.36 | 0.62 |
| WBC | 1.16 | (1.01, 1.33) | 0.036 | 0.30 | 1.19 | (0.96, 1.48) | 0.11 | 0.62 |
| MCV | 1.06 | (0.99, 1.14) | 0.10 | 0.40 | 1.01 | (0.93, 1.11) | 0.78 | 0.87 |
| RDW | 1.14 | (0.90, 1.44) | 0.29 | 0.63 | 3.28 | (0.68, 15.88) | 0.14 | 0.62 |
| HbF | 1.04 | (0.72, 1.52) | 0.82 | 0.92 | - | - | - | - |
| Neutrophils | 1.21 | (0.97, 1.52) | 0.10 | 0.40 | 1.28 | (0.94, 1.73) | 0.11 | 0.62 |
| Lymphocytes | 0.70 | (0.27, 1.79) | 0.46 | 0.82 | 0.49 | (0.08, 2.82) | 0.42 | 0.62 |
| Monocytes | 0.53 | (0.03, 8.32) | 0.65 | 0.88 | - | - | - | - |
| Absolute reticulocyte count | 0.99 | (0.97, 1.02) | 0.50 | 0.82 | 0.87 | (0.67, 1.13) | 0.30 | 0.62 |
| Any transplant | 9.98 | (2.22, 44.95) | 0.003 | 0.11 | - | - | - | - |
| Bone marrow | 4.48 | (0.54, 37.44) | 0.17 | 0.48 | 0.39 | (0.01, 26.82) | 0.66 | 0.81 |
| Liver | - | - | - | - | - | - | - | - |
| Lung | 7.77 | (1.73, 34.86) | 0.008 | 0.39 | 5.50 | (0.46, 66.56) | 0.18 | 0.62 |
| Osteoporosis | 0.89 | (0.18, 4.27) | 0.88 | 0.92 | - | - | - | - |
| Osteopenia | 1.46 | (0.29, 7.37) | 0.65 | 0.88 | 0.25 | (0.02, 3.95) | 0.32 | 0.62 |
| Bone marrow or associated hematological abnormalities | 2.52 | (0.63, 10.10) | 0.19 | 0.48 | 5.66 | (0.51, 62.66) | 0.16 | 0.62 |
| Bone marrow dysplasia | 1.16 | (0.27, 4.90) | 0.84 | 0.92 | 0.15 | (0.01, 5.51) | 0.30 | 0.62 |
| Pulmonary function tests |  |  |  |  |  |  |  |  |
| FEV1 absolute | 0.48 | (0.21, 1.10) | 0.08 | 0.39 | 0.35 | (0.05, 2.27) | 0.27 | 0.62 |
| FEV1 percent predicted | 0.99 | (0.96, 1.03) | 0.73 | 0.89 | 0.97 | (0.90, 1.04) | 0.37 | 0.62 |
| FVC absolute | 0.65 | (0.35, 1.20) | 0.17 | 0.48 | 0.37 | (0.06, 2.11) | 0.26 | 0.62 |
| FVC percent predicted | 1.00 | (0.97, 1.03) | 0.86 | 0.92 | 0.97 | (0.91, 1.03) | 0.33 | 0.62 |
| FEV1/FVC | 0.93 | (0.86, 1.02) | 0.11 | 0.40 | 1.01 | (0.80, 1.26) | 0.96 | 0.98 |
| DLCO corrected | 0.93 | (0.82, 1.04) | 0.21 | 0.48 | - | - | - | - |
| DLCO percent predicted corrected | 0.99 | (0.96, 1.02) | 0.52 | 0.82 | 1.16 | (0.81, 1.66) | 0.41 | 0.62 |
| CD4 absolute | 1.00 | (1.00, 1.00) | 0.58 | 0.84 | 1.00 | (1.00, 1.01) | 0.64 | 0.81 |
| CD8 absolute | 1.00 | (1.00, 1.00) | 0.21 | 0.48 | 1.00 | (0.99, 1.01) | 0.58 | 0.80 |
| 4/8 ratio | 0.10 | (0.01, 0.88) | 0.038 | 0.30 | 0.08 | (0.01, 0.95) | 0.045 | 0.62 |
| Absolute NK | 1.00 | (1.00, 1.01) | 0.73 | 0.89 | 0.99 | (0.97, 1.01) | 0.28 | 0.62 |
| ILD | 8.22 | (0.90, 58.05) | 0.06 | 0.39 | - | - | - | - |
| Lymphocyte telomere percentile |  |  |  |  |  |  |  |  |
| <1 | 0.51 | (0.11, 2.33) | 0.39 | 0.75 | - | - | - | - |
| >10 | - | - | - | - | - | - | - | - |
| Granulocyte telomere percentile |  |  |  |  |  |  |  |  |
| <1 | - | - | - | - | - | - | - | - |
| >10 | - | - | - | - | - | - | - | - |
| Abnormal cytogenetics | 1.74 | (0.33, 9.24) | 0.52 | 0.82 | - | - | - | - |
| Germline gene variant |  |  |  |  |  |  |  |  |
| *NAF1* | - | - | - | - | - | - | - | - |
| *NHP2* | - | - | - | - | - | - | - | - |
| *PARN* | - | - | - | - | - | - | - | - |
| *PARN/RTEL1* | - | - | - | - | - | - | - | - |
| *RTEL1* | 1.16 | (0.07, 19.75) | 0.92 | 0.92 | - | - | - | - |
| *TERC* | - | - | - | - | - | - | - | - |
| *TERT* | 1.29 | (0.14, 11.66) | 0.82 | 0.92 | - | - | - | - |
| *TINF2* | - | - | - | - | - | - | - | - |
| CH pathogenic/likely pathogenic variant | 1.31 | (0.32, 5.39) | 0.71 | 0.89 | - | - | - | - |
| *TP53* or *PPM1D* | 0.54 | (0.07, 4.50) | 0.57 | 0.84 | - | - | - | - |

Adjusted for bone marrow failure/associated hematological abnormalities, 4/8 ratio, ILD, and hepatic fibrosis/cirrhosis

BH = Benjamini-Hochberg correction

Reference groups: germline gene – None, Lymphocyte telomere percentile (1^st^-10^th^), Granulocyte telomere percentile (1^st^-10^th^)

### **Supplementary Table 6: Competing risk analysis of death and transplant (transplant as competing event)**

|  | SHR | 95% CI | *P* value |
| --- | --- | --- | --- |
| Age at TBD diagnosis | 1.07 | (1.03, 1.11) | <0.001 |
| Female gender | 0.85 | (0.34, 2.11) | 0.72 |
| Bone marrow failure/associated hematological abnormalities | 1.01 | (0.41, 2.46) | 0.98 |
| ILD | 12.35 | (1.58, 96.76) | 0.017 |
| Hepatic fibrosis/cirrhosis | 2.66 | (0.79, 8.93) | 0.11 |

SHR = Subdistribution Hazard Ratio

### **Supplementary Table 7: Parsimonious, clinically informed Cox proportional hazards model including all patients in the discovery cohort (n=113).**

|  | HR | 95% CI | *P* value |
| --- | --- | --- | --- |
| Age at diagnosis | 1.03 | (0.99, 1.07) | 0.2 |
| *TP53* or *PPM1D* P/LP | 1.6 | (0.6, 4.34) | 0.4 |
| ILD | 3.1 | (0.8, 12) | 0.07 |
| Age<56 years | 0.5 | (0.16, 1.4) | 0.2 |
| *TP53* or *PPM1D* P/LP variant | 1.5 | (0.56, 4.2) | 0.4 |
| ILD | 3.6 | (1, 13) | 0.03 |

HR=Hazard ratio, P/LP=pathogenic/likely pathogenic, ILD=interstitial lung disease

### **Supplementary Table 8: Parsimonious, clinically informed Cox proportional hazards model including stringently-defined TBD (clinical features plus lymphocyte telomere length below 1^st^ centile or a germline pathogenic/likely pathogenic variant, n=72).**

|  | HR | 95% CI | *P* value |
| --- | --- | --- | --- |
| Age<56 years | 0.4 | (0.1, 1.2) | 0.1 |
| *TP53* or *PPM1D* P/LP variant | 1.3 | (0.3, 4.5) | 0.7 |
| ILD | 4.4 | (1, 21) | 0.03 |

### **Supplementary Table 9. Table showing clinical characteristics of adult TBD ILD-evaluable patients (n=102), and stratification by presence or absence of ILD.**

|  | **No ILD**  **(N=38)** | **ILD**  **(N=64)** | ***P* value** |
| --- | --- | --- | --- |
| Age at referral, median (IQR) | 38.5 (19.0, 75.0) | 60.0 (28.0, 77.0) | **< 0.001*** |
| Age at diagnosis, median (IQR) | 38.5 (28, 47.8) | 60.5 (52, 66.5) | **<0.001*** |
| Males, n (%) | 18 (47) | 43 (67) | **0.048*** |
| MDS, n (%) | 4 (11) | 7 (11) | 1.00 |
| AML, n (%) | 2 (5) | 1 (2) | 0.6 |
| Bone marrow failure/associated hematological abnormalities, n (%) | 20 (53) | 29 (45) | 0.47 |
| Hgb (g/dL), median (IQR) | 12.6 (6.9, 16.6) | 13.7 (7.3, 17.0) | 0.23 |
| MCV (fL), median (IQR) | 98.0 (81.5, 125.1) | 100.3 (75.4, 127.1) | 0.12 |
| PLT (x10^9^/L), median (IQR) | 142.0 (2.0, 553.0) | 184.0 (5.0, 411.0) | 0.15 |
| WBC (x10^9^/L), median (IQR) | 4.2 (0.2, 10.0) | 6.5 (0.3, 26.9) | **< 0.001*** |
| Absolute reticulocyte count (x10^9^/L), median (IQR) | 63.0 (0.1, 176.1) | 64.3 (11.7, 174.0) | 0.73 |
| BM dysplasia, n (%) | 8 (21) | 12 (41) | 0.15 |
| Hepatic fibrosis stage, n (%), evaluable=19 |  |  | 0.8 |
| Stage 1-2 | 2 (7) | 3 (10) |  |
| Stage 2-3 | 2 (7) | 2 (7) |  |
| Stage 3-4 | 1 (3) | 3 (5) |  |
| Stage 4 or cirrhosis | 4 (11) | 2 (3) |  |
| Portosinusoidal vascular disorder, n (%), evaluable=81 | 4 (12) | 3 (6) | 0.45 |
| Bone disease (osteopenia/osteoporosis/fractures), n (%) | 6 (18) | 36 (72) | **< 0.001*** |
| Lymphocyte telomere percentile, evaluable=100 |  |  | **0.01*** |
| <1st | 23 (62) | 23 (37) |  |
| 1-10th | 14 (38) | 40 (63) |  |
| >10^th^ | 0 | 0 |  |
| Granulocyte telomere percentile, n (%), evaluable=100 |  |  | 0.98 |
| <1^st^ | 21 (62) | 40 (63) |  |
| 1-10th | 12 (35) | 21 (33) |  |
| >10^th^ | 1 (3) | 2 (3) |  |
| Abnormal cytogenetics, n (%), evaluable=49 | 3 (16) | 8 (27) | 0.49 |
| Germline variant, n (%), evaluable=102 |  |  | 0.33 |
| *RTEL1* | 4 (11) | 18 (28) |  |
| *TERC* | 5 (13) | 6 (9) |  |
| *TERT* | 23 (61) | 25 (39) |  |
| *TINF2* | 0 | 2 (3) |  |
| *NAF1* | 1 (3) | 2 (3) |  |
| *NHP2* | 0 | 1 (2) |  |
| *PARN* | 0 | 1 (2) |  |
| Somatic variant, n (%), evaluable=79 | 18 (62) | 35 (70) | 0.47 |
| P/LP pathogenic somatic variant,  evaluable=79  *TP53/PPM1D* P/LP variant, evaluable=76 | 13 (45)  5 (17) | 30 (61)  16 (34) | 0.16  0.11 |

### **Supplementary Table 10. Baseline Characteristics of the Penn adult TBD Cohort**

| **Characteristic** |  | **Overall** **(n=53)** | **No ILD (n=19)** | **ILD (n=34)** | ***P* value** |
| --- | --- | --- | --- | --- | --- |
| Age at diagnosis, years (IQR) |  | 51.0 (33.0, 62.0) | 32.0 (27.5, 38) | 59.5 (47.0, 66.0) | **<0.001*** |
| Germline variant, n (%), evaluable=45 |  | 41 (91) | 14 (88) | 29 (100) | **0.03*** |
| Lymphocyte telomere length percentile, evaluable=49  <1^st^ centile  1-10^th^ centile |  | 38 (72)  11 (21) | 13 (68)  4 (21) | 25 (74)  7 (21) | 0.8 |
| Male sex, n (%) |  | 38 (72%) | 12 (63%) | 26 (76%) | 0.30 |
| Transplant, n (%) |  | 17 (33%) | 2 (11%) | 15 (45%) | **0.014*** |
| Death, n (%) |  | 22 (42%) | 4 (21%) | 18 (53%) | **0.024*** |
| Hepatic fibrosis, n (%) |  | 17 (32%) | 1 (5%) | 16 (47%) | **0.002*** |

IQR: Inter-quartile range; ILD=interstitial lung disease.

**Supplementary Table 11: Univariable logistic regression analyses of the associations of CALIPER-derived CT measures with ILD.**

|  | **OR** | **95% CI** | ***P* value** |
| --- | --- | --- | --- |
| Restrictive | 1.04 | (1.02, 1.08) | 0.009* |
| Obstructive | 0.99 | (0.99, 1) | 0.11 |
| Normal | 1 | (1, 1.1) | 0.01* |
| Total volume | 0.99 | (0.99, 1) | 0.05 |
| Total VESS | 1.13 | (1.06, 1.3) | 0.006* |
| Age at first referral | 1.13 | (1.1, 1.2) | <0.001* |
| Male sex | 4.00 | (1.20, 15.43) | 0.03* |

ILD: Interstitial Lung Disease; CALIPER: Computer-Aided Lung Informatics for Pathology Evaluation and Rating; VESS: vascular-related structures.

**Supplementary table 12. Age- and sex-adjusted associations of CALIPER-derived CT measures with lung disease type in separate multivariable logistic regression models.**

|  | **OR** | **95% CI** | ***P* value** |
| --- | --- | --- | --- |
| *Restrictive lung disease* |  |  |  |
| Age at first referral | 1.07 | (0.99, 1.21) | 0.13 |
| Male sex | 2.36 | (0.1, 98.4) | 0.58 |
| Restrictive lung disease | 1.04 | (1.01, 1.09) | 0.05 |
| *Obstructive lung disease* |  |  |  |
| Age at first referral | 1.19 | (1.09, 1.4) | 0.003* |
| Male sex | 68.03 | (4.54, 5123.4) | 0.014* |
| Obstructive lung disease | 1.00 | (1.0, 1.01) | 0.03* |
| *Normal lung* |  |  |  |
| Age at first referral | 1.14 | (1.1, 1.3) | 0.002* |
| Male sex | 14.22 | (1.9, 267.8) | 0.028* |
| Normal | 1.00 | (0.99, 1) | 0.31 |
| *Total Lung Volume* |  |  |  |
| Age at first referral | 1.14 | (1.1, 1.3) | 0.001* |
| Male sex | 23.19 | (2.5, 675.4) | 0.022* |
| Total Lung Volume | 1.00 | (0.99, 1.0) | 0.2 |
| *Total VESS* |  |  |  |
| Age at first referral | 1.37 | (1.1, 2.5) | 0.10 |
| Male sex | 28.02 | (0.05, 925073.47) | 0.4 |
| Total VESS | 1.37 | (1.12, 2.2) | 0.043* |

CALIPER: Computer-Aided Lung Informatics for Pathology Evaluation and Rating; ILD: Interstitial Lung Disease; VESS: vascular-related structures.

### **Supplementary table 13. Longitudinal changes in CALIPER-derived CT measures at the first (P1) and second (P2) progression time points relative to baseline (P0).**

|  | **Estimate** | **Standard Error** | **Df** | **t value** | ***P* value** |
| --- | --- | --- | --- | --- | --- |
| *Restrictive* |  |  |  |  |  |
| (Intercept) | 494.18 | 112.80 | 16.53 | 4.38 | < 0.001* |
| P1 vs P0 | 96.60 | 75.04 | 36.50 | 1.29 | 0.21 |
| P2 vs P0 | 313.71 | 178.82 | 36.74 | 1.75 | 0.09 |
| *Obstructive* |  |  |  |  |  |
| (Intercept) | 172.93 | 62.33 | 18.06 | 2.77 | 0.013* |
| P1 vs P0 | -48.84 | 68.19 | 40.20 | -0.72 | 0.48 |
| P2 vs P0 | -102.37 | 161.86 | 40.93 | -0.63 | 0.53 |
| *Normal* |  |  |  |  |  |
| (Intercept) | 3600.06 | 351.37 | 16.10 | 10.25 | < 0.001* |
| P1 vs P0 | -552.16 | 211.39 | 35.89 | -2.61 | 0.013* |
| P2 vs P0 | -1325.29 | 503.93 | 36.10 | -2.63 | 0.013* |
| *Total volume* |  |  |  |  |  |
| (Intercept) | 4415.62 | 298.79 | 15.99 | 14.78 | < 0.001* |
| P1 vs P0 | -490.73 | 177.35 | 35.78 | -2.77 | 0.009* |
| P2 vs P0 | -1051.86 | 422.79 | 35.98 | -2.49 | 0.018* |
| *Total VESS* |  |  |  |  |  |
| (Intercept) | 152.55 | 10.50 | 16.99 | 14.53 | < 0.001* |
| P1 vs P0 | 9.81 | 8.99 | 37.74 | 1.09 | 0.28 |
| P2 vs P0 | 26.73 | 21.42 | 38.19 | 1.25 | 0.22 |

**Notes:** P0, baseline; P1, first progression time point; P2, second progression time point; df, degrees of freedom; VESS, vascular-related structures; CALIPER, Computer-Aided Lung Informatics for Pathology Evaluation and Rating. P1 and P2 estimates represent model-estimated differences relative to P0. Intercepts represent estimated baseline values, conditional on any other covariates included in the model. Values reported as P = 0.0000000 in the original output are presented as P <0.001.

**Supplementary Table 14. Univariable associations of CALIPER-derived CT measures and demographic characteristics with transplant-censored overall survival.**

|  | **Hazard ratio** | **95% CI** | ***P* value** |
| --- | --- | --- | --- |
| Restrictive | 1.00 | (1, 1.002) | 0.017* |
| Obstructive | 1.00 | (0.99, 1.00) | 0.65 |
| Normal | 1.00 | (1, 1.01) | 0.005* |
| Total volume | 0.99 | (0.99,1.00) | 0.053 |
| Total VESS | 1.01 | (1.001, 1.01) | 0.021* |
| Age at referral | 1.02 | (1.00, 1.05) | 0.034* |
| Male Sex | 1.15 | (0.60, 2.24) | 0.69 |

CALIPER: Computer-Aided Lung Informatics for Pathology Evaluation and Rating; ILD: Interstitial Lung Disease; VESS: vascular-related structures.

**Supplementary Table 15. Age-adjusted associations of CALIPER-derived CT measures with transplant-censored overall survival.**

| **Variable** | **HR** | **95% CI** | ***P* value** |
| --- | --- | --- | --- |
| *Restrictive lung disease* |  |  |  |
| Age at referral | 1.02 | (0.99, 1.04) | 0.15 |
| Restrictive | 1.00 | (0.99, 1.00) | 0.12 |
| *Obstructive lung disease* |  |  |  |
| Age at referral | 1.02 | (1, 1.05) | 0.027* |
| Obstructive | 1.00 | (0.99, 1) | 0.45 |
| *Normal lung* |  |  |  |
| Age at referral | 1.02 | (0.99, 1) | 0.21 |
| Normal lung | 0.99 | (1, 1) | 0.029* |
| *Total lung volume* |  |  |  |
| Age at referral | 1.02 | (0.99, 1) | 0.09 |
| Total lung volume | 0.99 | (0.99, 1) | 0.14 |
| *Total VESS* |  |  |  |
| Age at referral | 1.02 | (0.99, 1) | 0.14 |
| Total VESS | 1.01 | (0.99, 1) | 0.13 |

CALIPER: Computer-Aided Lung Informatics for Pathology Evaluation and Rating; CT: Computed Tomography; VESS: vascular-related structures.
